# Pain burden and MRI-estimated pace of aging: A four-cohort study of DunedinPACNI

**DOI:** 10.64898/2026.12.04.26369590

**Authors:** Alejandro Dorado, Pedro Antonio Valdés-Hernández, Roger B. Fillingim, Stephen A. Coombes, Natalie C. Ebner, Yenisel Cruz-Almeida

## Abstract

Whether pain severity is associated with an MRI-derived estimate of multisystem aging remains unclear. DunedinPACNI estimates this pace from a single structural MRI using a model trained on multisystem biomarker changes measured over 19 years; higher scores indicate faster estimated aging. We studied four adult cohorts with differing pain characteristics, comprising 459 participants, including 441 in primary analyses. Associations between Western Ontario and McMaster Universities Osteoarthritis Index pain severity and DunedinPACNI were adjusted for age, sex or gender, and site or scanner where applicable, then pooled using random-effects meta-analysis. Secondary analyses compared pain-impact groups; exploratory analyses examined physical performance, cognition, body mass index, and MRI- and blood-based aging measures. Greater pain severity was associated with higher DunedinPACNI in the largest cohort, recruited for knee pain (standardized β = 0.228, 95% CI 0.104–0.353); estimates elsewhere were positive but nonsignificant. The pooled association (β = 0.146, 95% CI 0.038–0.253) was not statistically significant under Hartung–Knapp inference or after excluding this cohort. In the knee-pain cohort, higher DunedinPACNI also accompanied greater pain impact. Associations with poorer physical and cognitive function, higher body mass index, greater brain-age and GrimAge differences, and higher DunedinPACE survived false-discovery-rate correction. In a separate cohort spanning younger and older adulthood, higher DunedinPACNI was associated with lower structural-image contrast and more surface reconstruction defects. These findings link pain severity to higher DunedinPACNI most clearly in a knee-pain population, while highlighting uncertain generalizability, image-quality considerations, and the need for longitudinal validation.

**Perspective:** In a cohort focused on knee pain, greater pain severity was associated with a faster MRI-estimated pace of multisystem aging. Estimates in the other cohorts were less conclusive. Lower structural image contrast accompanied both greater pain severity and higher DunedinPACNI.

## Introduction

Brain-age models use machine learning to estimate chronological age from structural magnetic resonance imaging (MRI), providing a framework for investigating whether chronic pain is accompanied by an older-appearing brain [6,7]. The difference between predicted and chronological age summarizes how an individual’s brain compares with age-related structural patterns. In chronic pain, studies have reported both higher brain-age differences and null findings, with associations varying across pain phenotypes and, in some samples, by sex [7,21,32,33].

Differences in sample characteristics, pain burden, prediction models, and MRI acquisition may contribute to these inconsistent findings [32,33]. In our multi-institutional study of 660 individuals across seven musculoskeletal pain datasets, brain-age differences were elevated in knee osteoarthritis but not chronic back pain, and scanner-related variability substantially influenced estimates [33]. Other studies associated high-impact knee pain with an older-appearing brain and linked pain impact with both brain and epigenetic aging measures [18,28]. Together, these observations highlight the importance of pain phenotype, severity, and interference when examining aging in chronic pain. However, whether pain is associated with an MRI-derived estimate of the pace of multisystem aging remains unclear.

A conventional brain-age gap describes deviation from chronological age; it does not directly measure the rate of biological decline [34]. Dunedin Pace of Aging Calculated from NeuroImaging (DunedinPACNI) was developed using changes in 19 cardiovascular, metabolic, renal, immune, pulmonary, and dental biomarkers measured between ages 26 and 45 in the Dunedin Study [11,34]. These changes were combined into a measure of how rapidly physiological function declined across organ systems. A machine-learning model was then trained to estimate this measure from structural MRI features acquired in 860 participants at age 45. Higher DunedinPACNI scores therefore indicate a faster estimated pace of multisystem aging [34]. External evaluation across 50,106 scans linked higher DunedinPACNI scores to poorer cognitive performance, faster hippocampal atrophy, progression to dementia, greater frailty, and subsequent chronic disease and mortality [34]. This broader health relevance is pertinent to chronic pain, which commonly co-occurs with multimorbidity [24]; chronic widespread pain has also been associated with excess mortality, although lifestyle factors account for a substantial part of that association [23]. DunedinPACNI therefore offers an opportunity to extend previous pain research beyond chronological-age prediction to an MRI-derived estimate of physiological aging.

To address this question, we examined pain severity and DunedinPACNI across four adult cohorts with differing pain characteristics, estimating associations within each cohort before combining them by meta-analysis. The Western Ontario and McMaster Universities Osteoarthritis Index (WOMAC) pain subscale served as the primary measure because it was available across cohorts and relevant to their knee osteoarthritis samples. We hypothesized that greater pain severity and impact would be associated with higher DunedinPACNI. Secondary analyses compared Graded Chronic Pain Scale (GCPS) impact groups where available, while exploratory analyses examined pain intensity and interference, demographic variation, physical and cognitive function, and other aging measures. Sensitivity analyses assessed the influence of participant selection, covariate specification, image quality, and FreeSurfer version. Together with evidence linking pain impact to epigenetic aging [28], these findings raise the question of whether pain burden is associated with an MRI-derived estimate of the pace of multisystem aging, extending previous work focused on an older-appearing brain.

## Materials and Methods

### Cohorts

This cross-sectional analysis included participants from four adult cohorts: Understanding Pain and Limitations in Osteoarthritic Disease 2 (UPLOAD-2), Understanding Pain Biology in Elders Across Time (UPBEAT), Understanding Cognition, Oxytocin, and Pain in Elders (UCOPE), and Neuromodulatory Examination of Pain and Mobility Across the Lifespan (NEPAL).

UPLOAD-2 is a prospective cohort conducted at the University of Florida and the University of Alabama at Birmingham, including community-dwelling adults with and without knee pain [28] . UPBEAT is a University of Florida longitudinal study of pain and mobility in community-dwelling older adults. UCOPE is a randomized, double-blind crossover study of intranasal oxytocin in adults with chronic pain, predominantly knee osteoarthritis [8]. NEPAL examines age-related differences in pain and function in younger and older adults with and without chronic pain [7,33]. Detailed cohort descriptions, eligibility criteria, and characteristics of the present samples are provided in Supplementary Material 1.

One MRI observation was selected per participant. Baseline MRI was preferred in UPLOAD-2, UPBEAT, and NEPAL; when unavailable, the earliest available scored MRI was selected. In UCOPE, the initial baseline MRI (session 1) was preferred; when unavailable, the second-period baseline MRI obtained after washout (session 3) was selected.

All parent studies received institutional review board approval, and participants provided informed consent. UPLOAD-2 was approved at both participating institutions; UPBEAT, UCOPE, and NEPAL were approved at the University of Florida. Available approval identifiers are provided in Supplementary Material 1.

### Study registration and public involvement

This secondary analysis was not preregistered. Patients were not involved in its design.

### MRI acquisition and preprocessing

High-resolution T1-weighted anatomical images were acquired on 3-T scanners using three-dimensional turbo field echo or magnetization-prepared rapid gradient echo sequences, with an acquired spatial resolution of 1 mm isotropic. MRI was performed at the University of Florida for all cohorts and additionally at the University of Alabama at Birmingham for UPLOAD-2. Scanner platforms and acquisition parameters varied across cohorts and sites; detailed protocols are provided in Supplementary Material 2; published acquisition descriptions are available for contributing datasets [7,33].

T1-weighted images were processed using the cross-sectional stream of FreeSurfer version 7.4.1 [13]. Regional anatomical measures, including gray–white matter signal intensity ratios, were extracted from these reconstructions for DunedinPACNI estimation. Processing and scoring details are provided in Supplementary Material 2.

### DunedinPACNI estimation

DunedinPACNI was calculated by applying the published model of Whitman et al. [34] to structural measurements extracted using FreeSurfer 7.4.1. The model takes 315 anatomical features as inputs, including cortical thickness, surface area, gray-matter volume and gray–white matter signal intensity ratios, together with subcortical, cerebellar and ventricular volumes. Cortical measurements were defined using the Desikan–Killiany atlas [10,34]. These features were combined using the published regression weights and intercept to produce one DunedinPACNI score per scan. The same model was applied across all four cohorts without refitting or modifying its coefficients. Scores were generated using the DunedinPACNI R package, version 0.0.0.1, under R 4.3.3. All required features were available for every scored scan, so no imputation was needed. Further implementation details are provided in Supplementary Material 2.

Higher DunedinPACNI scores indicate a faster estimated pace of aging. Raw scores were standardized within each model’s complete-case sample, as described below. Cohort-standardized scoring exports and their derivation are documented in Supplementary Material 2.

## Clinical measures

### Participant characteristics

Age, the study-recorded sex or gender variable, race, and ethnicity were obtained from the parent-study records. Body mass index was expressed in kg/m². Baseline assessments characterized pain and function, according to instrument availability in each parent study.

### Pain severity

The Western Ontario and McMaster Universities Osteoarthritis Index (WOMAC) is a 24-item self-report instrument assessing pain, stiffness, and physical-function difficulty [2]. The present study used the five-item pain subscale. Items are rated from 0 to 4, yielding a total of 0–20, with higher scores indicating greater pain severity.

### Pain intensity and impact

The Graded Chronic Pain Scale (GCPS) assesses pain intensity and pain-related disability using a six-month reference period [20]. Characteristic pain intensity is calculated from current, average, and worst pain ratings on 0–10 scales, averaged and multiplied by 10 to yield a 0–100 score. The scale grades pain from 0 (no pain) to IV (high disability and severely limiting pain), incorporating intensity, interference, and activity limitation. Higher interference scores indicate greater disruption of daily activities.

### Pain distribution and pain status

Pain distribution was characterized by the number of anatomical locations at which participants reported pain, with higher counts indicating pain at more sites. Pain presence was characterized using the parent study’s recorded pain-status classification.

### Physical performance and global cognition

The Short Physical Performance Battery (SPPB) assesses lower-extremity function through standing balance, walking speed, and repeated chair stands [15]. Each component is scored from 0 to 4, producing a total of 0–12, with higher scores indicating better performance. The Montreal Cognitive Assessment (MoCA) is a brief assessment of global cognition covering memory, attention, executive and visuospatial abilities, language, abstraction, and orientation [26]. Total scores range from 0 to 30, with higher scores indicating better cognitive performance.

### Additional aging biomarkers

Additional aging biomarkers were examined in UPLOAD-2 using previously generated estimates. MRI-derived brain age was obtained using the LocalizedBrainAge U-Net model, which predicts chronological age from structural MRI [29]. Brain-age difference was calculated as predicted age minus chronological age, with positive values indicating an older-appearing brain. DNA methylation was measured using the Illumina Infinium MethylationEPIC BeadChip and processed using minfi [1,14]. Methylation-based measures comprised the Horvath, Hannum, Skin and Blood, PhenoAge and GrimAge clocks, together with DNA methylation-estimated telomere length and DunedinPACE. For each age-estimating clock, age difference was calculated as estimated age minus chronological age. Telomere length was analyzed separately as a length estimate rather than an age difference. DunedinPACE estimates the pace of physiological aging from DNA methylation and was analyzed without subtracting chronological age [3]. Biomarker processing, the original references for each methylation measure, and derivation details are provided in Supplementary Material 3.

## Statistical analysis

Continuous variables were summarized as means and standard deviations (SDs), and categorical variables as frequencies and percentages. Analyses included one MRI observation per participant, selected as described above, and used baseline clinical measures unless otherwise specified. Complete-case analysis was performed separately for each model, without imputation. DunedinPACNI and continuous exposures were standardized to a mean of zero and an SD of one within each model’s analytic sample; binary exposures were not standardized. Age covariates were retained in years.

## Primary analysis

Associations between WOMAC pain and DunedinPACNI were estimated using cohort-specific multivariable linear regression. Models adjusted for chronological age and the study-recorded sex or gender variable, with additional adjustment for recruitment site in UPLOAD-2 and scanner in NEPAL. UPBEAT used recorded gender identity. Standardized coefficients represent the difference in DunedinPACNI, in SD units, per SD higher WOMAC pain. Model-based standard errors and the residual degrees of freedom were used to calculate 95% confidence intervals (CIs) and two-sided P values.

Cohort-specific estimates were pooled using inverse-variance random-effects meta-analysis, with between-cohort variance (τ²) estimated by the DerSimonian–Laird method [9]. Heterogeneity was assessed using Cochran’s Q and summarized by I² and τ² [17]. Pooled inference used normal approximation. Given the small number of cohorts, sensitivity analyses used the unmodified Hartung–Knapp method with the same τ² estimate and a t distribution with three degrees of freedom [16]. The influence of individual cohorts was examined by sequentially omitting each cohort and repeating the meta-analysis.

## Secondary analyses

In UPLOAD-2 and UPBEAT, adjusted linear regression compared DunedinPACNI between participants with GCPS grades III–IV and those with grades 0–II. Models included the same covariates as the corresponding primary analysis. In NEPAL, pain presence was examined as a binary exposure, adjusting for age, sex, and scanner. Coefficients for binary exposures represent adjusted between-group differences in DunedinPACNI SDs.

## Exploratory analyses

Pearson correlations quantified unadjusted associations between chronological age and DunedinPACNI within each cohort. Modification of the WOMAC association by sex or gender was evaluated by adding an interaction term to the corresponding primary model, retaining both main effects and all covariates.

Following the primary analyses, we conducted additional post hoc analyses in UPLOAD-2, where the WOMAC association showed the strongest statistical evidence and the clinical and biomarker measures were available. These analyses examined whether DunedinPACNI was associated with additional dimensions of pain, physical and cognitive function, and other indicators of biological aging. Partial Pearson correlations, adjusted for age, sex, and recruitment site, examined associations of DunedinPACNI with WOMAC pain, GCPS pain intensity, interference and grade, number of pain sites, SPPB, MoCA, body mass index, MRI-derived brain-age difference, and seven DNA methylation measures. GCPS grade was modeled numerically. The methylation measures comprised Horvath, Hannum, Skin and Blood, PhenoAge, and GrimAge estimates, methylation-estimated telomere length, and DunedinPACE. Biomarker definitions and processing details are provided in Supplementary Material 3. Multiplicity was addressed across these 16 comparisons using the Benjamini–Hochberg procedure, with a false discovery rate threshold of q < 0.05 [4]. These analyses were interpreted as exploratory.

## Sensitivity and quality control analyses

Sensitivity analyses restricted observations to baseline MRI, added a quadratic age term to the primary models using identical complete cases, and incorporated the first available follow-up pain assessment when baseline pain was missing. Additional analyses excluded GCPS grade 0 from the reference group and restricted the NEPAL pain-presence analysis to participants aged 45 years or older. To describe the contribution of covariate adjustment, WOMAC coefficients and their 95% CIs were examined across unadjusted, age- and sex- or gender-adjusted, and fully adjusted models using identical complete cases within each cohort. Full primary-model covariate estimates are reported in Supplementary Material 4.

In NEPAL, we examined whether structural image quality covaried with WOMAC pain severity or reported pain presence and whether it influenced the estimated association between WOMAC pain severity and DunedinPACNI. Quality measures comprised T1-weighted contrast-to-noise ratio (CNR) from MRIQC 0.15.1 [12] and total surface holes, an index of FreeSurfer reconstruction defects related to structural image quality [31]. Associations of each quality measure with DunedinPACNI and WOMAC pain severity were assessed using partial Pearson correlations and linear regression adjusted for age, sex, and scanner. Separately, quality measures were compared by reported pain presence using unadjusted Welch t tests and linear regression adjusted for the same covariates.

To assess the influence of structural image quality on the pain association, the primary NEPAL WOMAC model was repeated with additional adjustment for CNR and surface holes, individually and jointly, using identical complete cases. Further sensitivity analyses excluded scans above the 95th percentile of total holes or with more than 200 holes; exclusions were confined to these analyses. Quality-control tests were exploratory, two-sided, and uncorrected for multiple comparisons. Details of quality measures, standardization, thresholds, estimates, and sample sizes are provided in Supplementary Material 4.

To assess sensitivity to FreeSurfer version, UPLOAD-2 WOMAC models were repeated using DunedinPACNI scores calculated from anatomical measurements obtained with versions 7.1.0 and 7.4.1, using identical complete cases. Paired-score agreement was assessed using Pearson correlation, the two-way absolute-agreement single-measure intraclass correlation coefficient [19], and Bland–Altman analysis [5]. Limits of agreement were calculated as the mean paired difference ±1.96 SDs of the differences. Paired t tests assessed mean differences; regression of paired differences on paired means assessed proportional bias.

All tests were two-sided. Regression estimates are reported with 95% CIs. The 16 exploratory correlations in UPLOAD-2 were evaluated using Benjamini–Hochberg-adjusted q values, with q < 0.05 defining statistical significance. For all other analyses, P values were unadjusted for multiple comparisons and evaluated against a threshold of 0.05. Secondary and exploratory findings were interpreted as hypothesis-generating. Analyses were performed in Python 3.12.14 using NumPy 2.3.5 and pandas 3.0.1, with NEPAL quality-control analyses performed in R 4.4.2.

OpenAI Codex assisted with the preparation of analysis scripts.

## Open materials

The published DunedinPACNI scoring software is publicly available. Supplementary Materials 1–4 describe participant selection, MRI acquisition and scoring, additional biomarkers, and sensitivity analyses.

## Results

### Study samples

The imaging sample comprised 459 participants from UPLOAD-2 (n = 207), NEPAL (n = 108), UPBEAT (n = 94), and UCOPE (n = 50). Complete data for the primary WOMAC analysis were available for 441 participants (206, 95, 92, and 48, respectively; Table 1). Mean age in the primary analytic samples ranged from 58.1 to 69.1 years. Cohort descriptions, participant selection, and detailed characteristics of the selected MRI samples are provided in Supplementary Material 1.

**Table 1.**
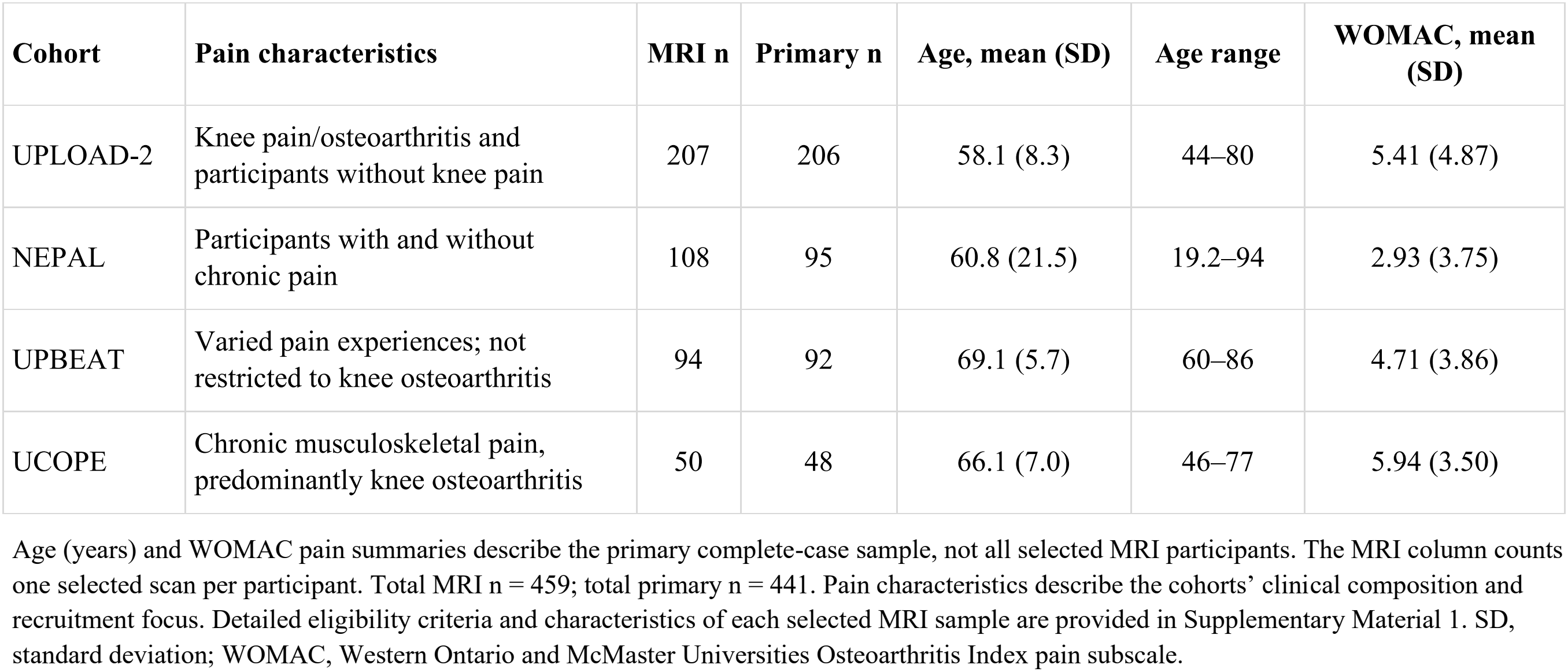
Overview of the study samples.

### Pain severity and DunedinPACNI across cohorts

Greater WOMAC pain severity was associated with higher DunedinPACNI in UPLOAD-2 (standardized β = 0.228, 95% CI 0.104 to 0.353, P < 0.001). Associations were positive but not statistically significant in NEPAL (β = 0.065, 95% CI −0.070 to 0.200, P = 0.339), UPBEAT (β = 0.051, 95% CI −0.150 to 0.252, P = 0.613), and UCOPE (β = 0.284, 95% CI −0.006 to 0.574, P = 0.055). After adjustment for the other model variables, DunedinPACNI was higher at the University of Alabama at Birmingham than at the University of Florida in UPLOAD-2 (adjusted difference = 0.457 SD, 95% CI 0.204 to 0.709, P < 0.001) and lower for Philips than Siemens acquisitions in NEPAL (−0.781 SD, 95% CI −1.155 to −0.408, P < 0.001). Covariate estimates and comparisons across adjustment models are provided in Supplementary Material 4.

Random-effects meta-analysis yielded a positive pooled association (β = 0.146, 95% CI 0.038 to 0.253, P = 0.008; I² = 38.9%; Figure 1). The association was not statistically significant under Hartung–Knapp inference (β = 0.146, 95% CI −0.025 to 0.316, P = 0.073). In leave-one-cohort-out analyses, pooled estimates ranged from 0.092 to 0.186. Omitting UPLOAD-2 yielded the smallest estimate, which was not statistically significant (β = 0.092, 95% CI −0.015 to 0.199, P = 0.091); the pooled association remained significant when each of the other cohorts was omitted under conventional inference (Table 2).

**Figure 1.**
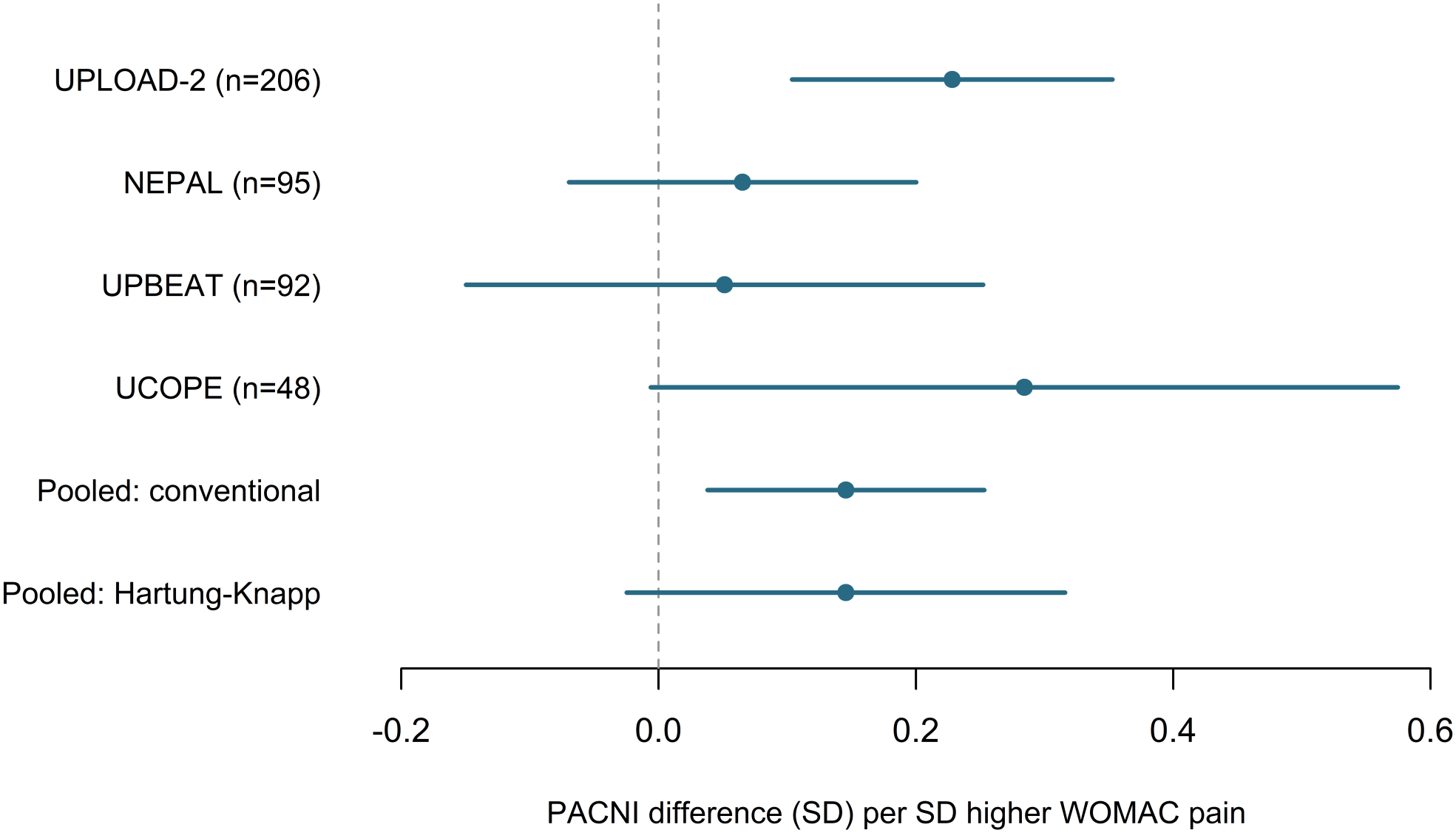
Associations between pain severity and DunedinPACNI across four cohorts. Points and horizontal lines represent standardized regression coefficients and 95% confidence intervals for the association between WOMAC pain severity and DunedinPACNI. Models adjusted for age and the recorded sex or gender variable, with additional adjustment for recruitment site in UPLOAD-2 and scanner in NEPAL. Analyses included 441 participants, each contributing one MRI observation. Coefficients represent the difference in DunedinPACNI SDs per SD higher WOMAC pain. Both pooled estimates used DerSimonian–Laird random-effects meta-analysis; confidence intervals were calculated using conventional normal-approximation inference or unmodified Hartung–Knapp inference with three degrees of freedom. The dashed vertical line indicates no association. WOMAC, Western Ontario and McMaster Universities Osteoarthritis Index; SD, standard deviation.

**Table 2.**
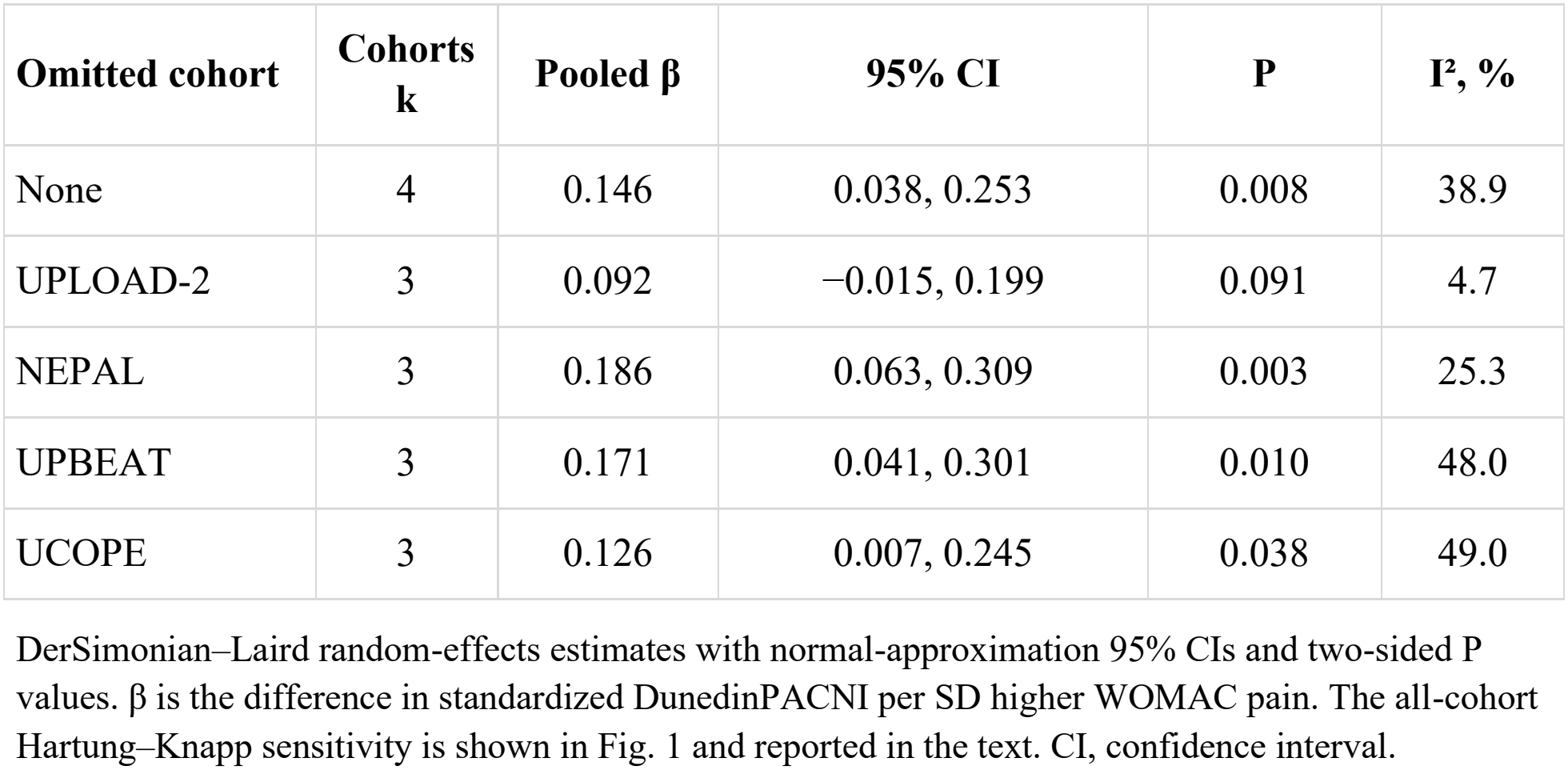
Leave-one-cohort-out meta-analysis.

### DunedinPACNI across pain impact groups

In UPLOAD-2, participants with GCPS grades III–IV had higher DunedinPACNI than those with grades 0–II (adjusted difference = 0.372 SD, 95% CI 0.094 to 0.651, P = 0.009; n = 203). No statistically significant group difference was observed in UPBEAT (−0.132 SD, 95% CI −0.596 to 0.332, P = 0.573; n = 93). Excluding participants with grade 0 did not change this pattern: the difference remained positive and significant in UPLOAD-2 (0.380 SD, 95% CI 0.081 to 0.679, P = 0.013; n = 171), whereas UPBEAT showed no significant difference (−0.182 SD, 95% CI −0.663 to 0.298, P = 0.452; n = 75). In NEPAL, pain presence was not significantly associated with DunedinPACNI in the full sample (−0.020 SD, 95% CI −0.324 to 0.284, P = 0.897; n = 96) or among participants aged 45 years or older (−0.170 SD, 95% CI −0.644 to 0.303, P = 0.475; n = 75). Full sensitivity estimates are provided in Supplementary Material 4.

### Exploratory associations

DunedinPACNI was positively correlated with chronological age in UPLOAD-2 (r = 0.349, P < 0.001; n = 207), NEPAL (r = 0.762, P < 0.001; n = 107), UPBEAT (r = 0.330, P = 0.001; n = 94), and UCOPE (r = 0.341, P = 0.015; n = 50; see Figure 2). There was no evidence that the WOMAC association differed by sex or gender within cohorts (interaction P = 0.148, 0.808, 0.675, and 0.768, respectively).

**Figure 2.**
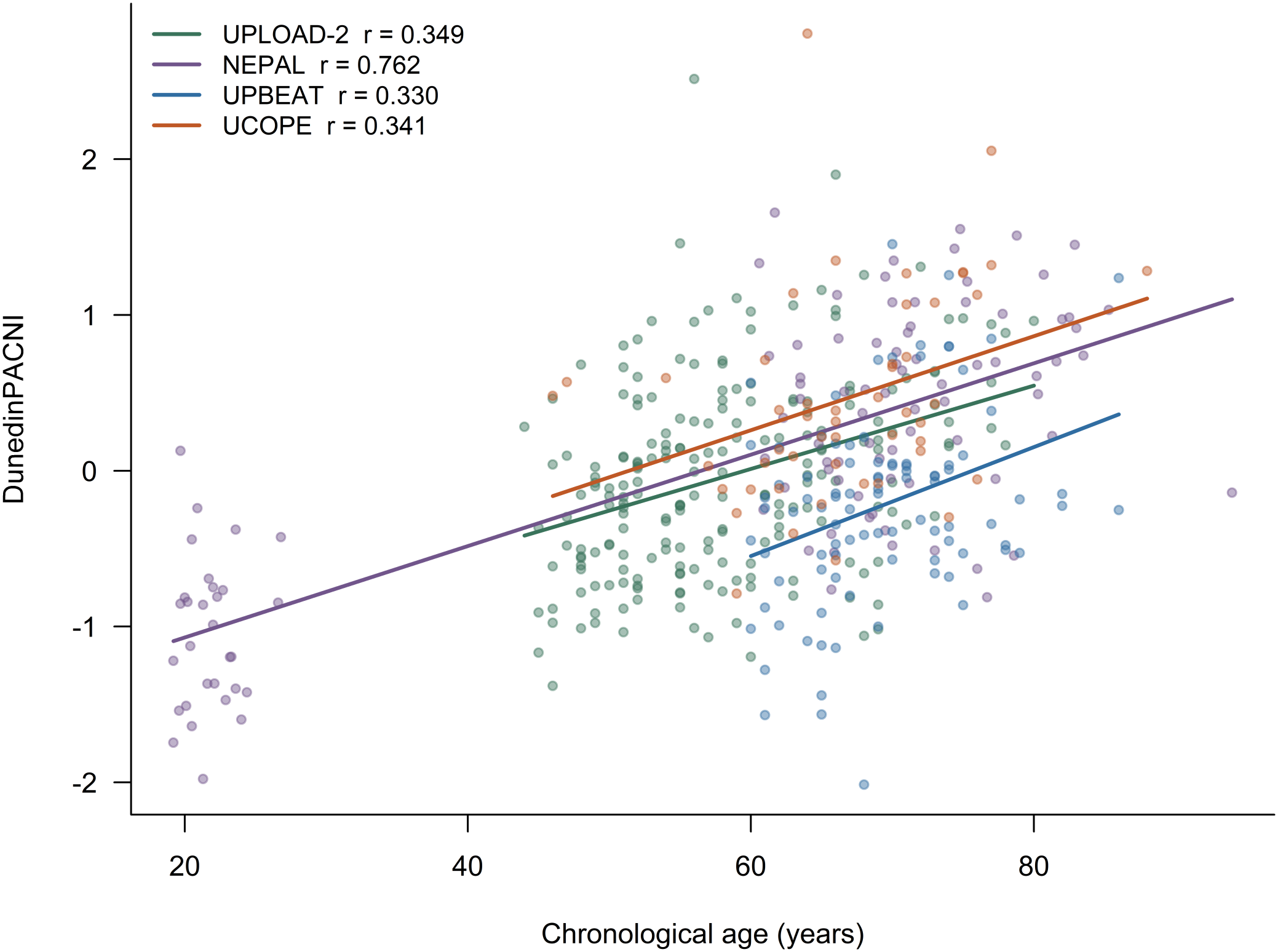
Chronological age and DunedinPACNI across four cohorts. Each point represents one participant with available age and DunedinPACNI data: UPLOAD-2, n = 207; NEPAL, n = 107; UPBEAT, n = 94; and UCOPE, n = 50. Solid lines show cohort-specific unadjusted linear fits within the observed age ranges. Values in the legend are Pearson correlation coefficients. These descriptive associations reflect cross-sectional differences between participants rather than within-person aging.

In UPLOAD-2, 10 of 16 covariate-adjusted correlations met the false-discovery-rate threshold of q < 0.05 (Table 3; Figure 3). Higher DunedinPACNI was associated with greater WOMAC pain, GCPS pain intensity and interference, higher GCPS grade and BMI, lower SPPB and MoCA scores, and higher MRI-derived brain-age difference and GrimAge difference. DunedinPACE was also positively associated with DunedinPACNI (partial r = 0.226, P = 0.003, q = 0.007; n = 179). Correlations with the remaining measures did not survive correction.

**Table 3.** Adjusted correlations with DunedinPACNI in UPLOAD-2.

| **Measure** | **n** | **Partial r** | **P** | **q** |
|---|---|---|---|---|
| WOMAC pain | 206 | 0.247 | <0.001 | **0.002** |
| GCPS pain intensity | 205 | 0.190 | 0.007 | **0.014** |
| GCPS interference | 205 | 0.208 | 0.003 | **0.007** |
| GCPS grade | 203 | 0.182 | 0.010 | **0.017** |
| Number of pain sites | 207 | 0.036 | 0.614 | 0.702 |
| SPPB | 207 | −0.240 | <0.001 | **0.002** |
| MoCA | 207 | −0.225 | 0.001 | **0.004** |
| BMI | 207 | 0.264 | <0.001 | **0.001** |
| MRI-derived brain-age difference | 205 | 0.418 | <0.001 | **<0.001** |
| Horvath age difference | 174 | −0.032 | 0.675 | 0.720 |
| Hannum age difference | 174 | −0.012 | 0.880 | 0.880 |
| Skin and Blood age difference | 174 | 0.080 | 0.299 | 0.436 |
| PhenoAge difference | 174 | −0.053 | 0.488 | 0.651 |
| GrimAge difference | 174 | 0.175 | 0.022 | **0.035** |
| DNAm-estimated telomere length | 174 | −0.039 | 0.609 | 0.702 |
| DunedinPACE | 179 | 0.226 | 0.003 | **0.007** |

Partial Pearson correlations adjusted for age, sex, and recruitment site; sample size varies with complete-case availability. P values are two-sided; q values were calculated across all 16 comparisons using the Benjamini–Hochberg procedure. Bold q values indicate associations significant after false discovery rate correction (q < 0.05). GCPS grade was treated numerically. Age-difference measures represent estimated age minus chronological age. Telomere length is a length estimate; higher values indicate greater estimated telomere length. DunedinPACE estimates the pace of aging, with higher values indicating faster estimated aging. Neither is an age-difference measure. BMI, body mass index; DNAm, DNA methylation; GCPS, Graded Chronic Pain Scale; MoCA, Montreal Cognitive Assessment; SPPB, Short Physical Performance Battery. Biomarker methods are described in Supplementary Material 3.

**Figure 3.**
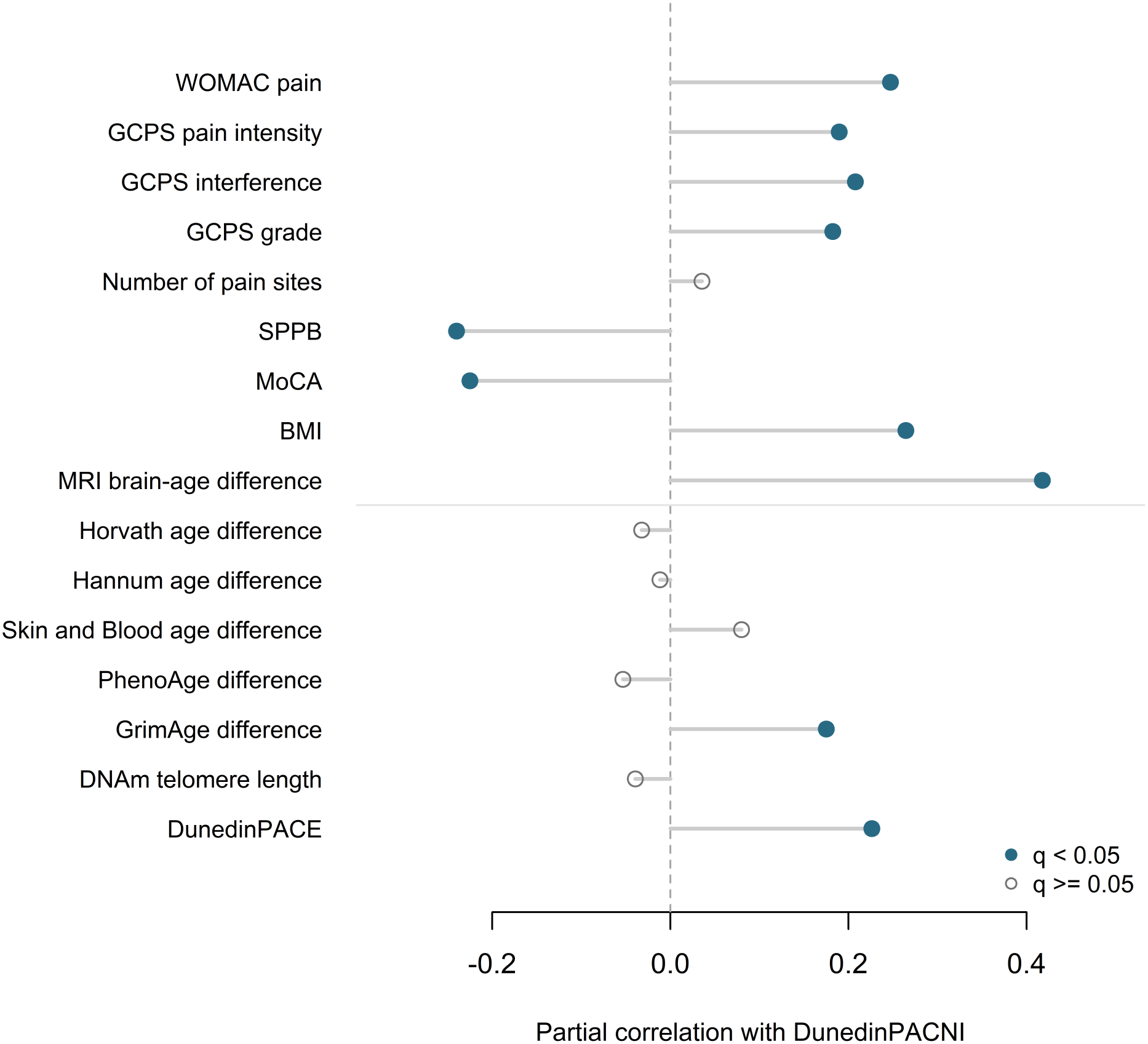
Exploratory clinical and aging-measure correlations with DunedinPACNI in UPLOAD-2. Points represent partial Pearson correlations adjusted for age, sex, and recruitment site. Filled points indicate q < 0.05 following Benjamini–Hochberg correction across all 16 comparisons; open points indicate q ≥ 0.05. Horizontal segments connect estimates to zero and do not represent confidence intervals. Sample sizes vary with complete-case availability and are reported with P and q values in Table 3. Age-difference measures represent estimated age minus chronological age. DNAm telomere length is a length estimate, with higher values indicating greater estimated telomere length. DunedinPACE estimates the pace of aging, with higher values indicating faster estimated aging; it is not an age-difference measure. Higher SPPB and MoCA scores indicate better performance. Biomarker methods are described in Supplementary Material 3. BMI, body mass index; DNAm, DNA methylation; GCPS, Graded Chronic Pain Scale; MoCA, Montreal Cognitive Assessment; SPPB, Short Physical Performance Battery; WOMAC, Western Ontario and McMaster Universities Osteoarthritis Index.

### Sensitivity analyses and image quality

The conventional pooled WOMAC estimate was similar after restriction to the first MRI session (β = 0.159, P = 0.012) and inclusion of a quadratic age term (β = 0.155, P = 0.009). Additional clinical-data and processing-version analyses are reported in Supplementary Material 4. In NEPAL, higher DunedinPACNI was associated with lower T1 contrast-to-noise ratio (partial r = −0.361, P < 0.001) and more surface reconstruction holes (partial r = 0.256, P = 0.009), after adjustment for age, sex, and scanner (both n = 107; Figure 4).

**Figure 4.**
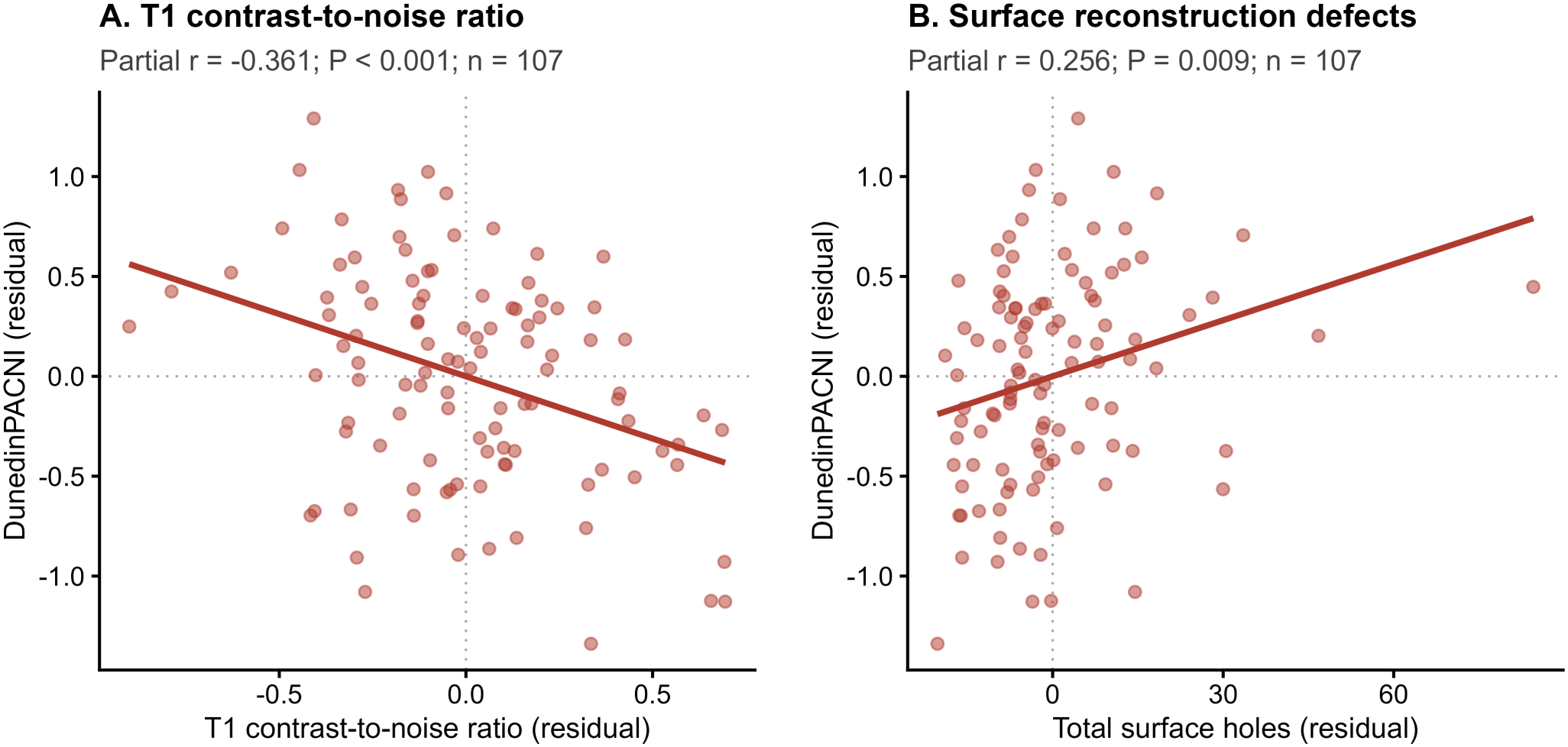
Structural image quality and DunedinPACNI in NEPAL. Associations of DunedinPACNI with (A) T1-weighted contrast-to-noise ratio and (B) total FreeSurfer surface holes. Both axes show residuals after adjustment for chronological age, sex, and scanner, using the same 107 participants with complete data. Points represent individual participants, solid lines show linear fits, and dotted lines indicate zero residuals. Higher contrast-to-noise ratio indicates better contrast, whereas more surface holes indicate greater reconstruction defects. Partial Pearson correlations are shown with two-sided nominal P values calculated using the full regression model’s residual degrees of freedom (102). WOMAC pain was not included as a covariate in these plots. Pain–quality associations and quality-adjusted WOMAC models are reported in Supplementary Material 4.

Image quality also varied with pain. In unadjusted comparisons, participants reporting pain had lower mean CNR than participants without pain (3.31 vs 3.51, P = 0.030). After adjustment for age, sex, and scanner, this difference was not statistically significant (−0.311 SD, 95% CI −0.672 to 0.051, P = 0.091; n = 96). Greater WOMAC pain severity was associated with lower CNR (partial r = −0.258, P = 0.013; n = 95). The remaining adjusted associations of pain severity or pain status with quality measures were not significant (Supplementary Material 4, Table S4.13).

The WOMAC–DunedinPACNI coefficient decreased from β = 0.065 (P = 0.339) to β = 0.009 (P = 0.892) after additional CNR adjustment and to β = 0.002 (95% CI −0.129 to 0.132, P = 0.980) after joint adjustment for CNR and surface holes (all n = 95). Excluding the six scans with the highest hole counts yielded β = 0.052 (95% CI −0.086 to 0.191, P = 0.454; n = 89). Full quality-control associations and sensitivity results are reported in Supplementary Material 4.

## Discussion

To our knowledge, this study provides the first evaluation of DunedinPACNI in relation to musculoskeletal pain, drawing on data from four adult cohorts. Greater pain severity was associated with higher DunedinPACNI in UPLOAD-2, while positive estimates in the other cohorts remained uncertain. The pooled association was modest and sensitive to cohort inclusion and the method used to quantify uncertainty. Within UPLOAD-2, the pattern extended beyond pain severity: higher DunedinPACNI accompanied greater pain-related impact, poorer physical and cognitive function, higher MRI-derived brain-age and GrimAge differences, and higher DunedinPACE. Interpretation of these findings also requires consideration of image quality, which was related to both DunedinPACNI and pain severity in NEPAL. The study extends previous associations between pain and an older-appearing brain to an MRI-derived estimate of multisystem aging, with the clearest evidence in a cohort focused on knee pain.

Within UPLOAD-2, higher DunedinPACNI accompanied greater pain severity, intensity and interference, as well as higher pain-related impact. This pattern extends earlier findings from the same source cohort linking high-impact knee pain to older brain-age estimates derived from chronological-age prediction models, providing evidence of a related association with an MRI-derived pace-of-aging measure [18]. The convergence across pain dimensions suggests that the association encompasses both symptom severity and disruption of daily life. Previous findings nevertheless vary across pain populations: higher brain-predicted age differences have been reported in osteoarthritis than in chronic back pain or pain-free participants, whereas a study of patients receiving specialist treatment for mixed chronic pain found no group difference [32,33]. In the present study, UCOPE, whose participants predominantly had knee osteoarthritis, yielded a positive estimate comparable to UPLOAD-2’s, but with substantially less precision. NEPAL and UPBEAT provided less conclusive evidence in populations differing in age distribution, pain characteristics, and recruitment criteria. These differences may affect the range and meaning of WOMAC scores, given the instrument’s original focus on hip and knee osteoarthritis [2]. Generalizability across ages also warrants consideration: DunedinPACNI was developed using MRI acquired at age 45, and its authors acknowledged that a model trained in older adults might generalize more readily to older populations, despite demonstrating associations with aging-related outcomes in those populations [34]. Clinical composition, age, and statistical precision therefore warrant consideration, but the present analyses cannot determine whether they explain the variation in associations across cohorts.

Beyond pain burden, the exploratory findings in UPLOAD-2 linked higher DunedinPACNI to poorer physical performance, lower cognitive scores and higher BMI, placing the pain associations within a broader pattern of functional and metabolic vulnerability. These associations are consistent with the original DunedinPACNI study, in which higher scores were associated with poorer physical and cognitive function in the Dunedin cohort and with frailty and cognitive impairment in external validation samples [34]. Earlier work in UPLOAD-2 using a chronological-age prediction model also linked older-appearing brains to greater pain impact and poorer physical performance [27]. The present findings extend this pattern to a measure trained on physiological aging rather than chronological age, although the shared source cohort limits their independence from previous evidence. The association with BMI is also consistent with the measure’s multisystem origins, although BMI contributed to the physiological aging target used in its development [34]. Together, these findings show that the MRI-derived aging estimate associated with pain burden also captures variation in clinically relevant aspects of function and health; they do not establish whether it provides information beyond existing clinical assessments or conventional brain-age measures.

Interpreting these clinical associations also requires attention to image quality, as illustrated by the NEPAL findings. Higher DunedinPACNI was associated with lower T1-weighted contrast-to-noise ratio and more surface reconstruction defects, while greater pain severity was itself associated with lower contrast-to-noise ratio. Because structural image quality covaried with both pain severity and DunedinPACNI, it could influence their estimated association. Consistent with this concern, the small, statistically uncertain association between WOMAC pain severity and DunedinPACNI in NEPAL approached zero after adjustment for structural image quality. Discomfort-related motion offers one possible explanation: experimental work shows that motion can reduce estimated cortical thickness and gray-matter volume, even in scans that pass visual quality assessment [30], and can introduce systematic bias into brain-age predictions [25]. Motion during T1 acquisition was not directly measured, so its contribution to these associations remains uncertain. These findings underscore the importance of examining image quality in relation to both pain and the imaging biomarker, and of assessing whether their association persists after quality adjustment.

Alongside these quality considerations, the associations with age and other aging measures provide complementary evidence of DunedinPACNI’s relevance in these cohorts. Higher scores accompanied older chronological age in all four samples, although this cross-sectional pattern should be distinguished from measuring individual rates of change. In UPLOAD-2, the association with LocalizedBrainAge-derived brain-age difference suggests partial convergence between a measure trained on physiological aging and one trained to predict chronological age, consistent with their overlapping but distinct information in the original DunedinPACNI study [34]. Among the methylation measures, GrimAge difference and DunedinPACE remained associated with DunedinPACNI after correction for multiple comparisons. The GrimAge finding parallels a modest association between GrimAge difference and brain-age difference previously reported in the same source cohort using a different MRI model [28]. GrimAge’s development around mortality risk, incorporating methylation surrogates of smoking exposure and circulating proteins, offers a plausible context for this association with a measure of multisystem aging [22]. The modest association with DunedinPACE provides complementary evidence of convergence between MRI- and methylation-derived estimates of the pace of physiological aging [3]. Together, these associations suggest partially overlapping information across aging measures, rather than interchangeability. Finally, the high agreement between DunedinPACNI estimates obtained using different FreeSurfer versions supports consistency across processing versions in UPLOAD-2. This complements the strong test–retest reliability reported in the original study, while addressing a different aspect of measurement reproducibility [34].

Several limitations should guide interpretation. The cross-sectional design precludes establishing whether higher DunedinPACNI precedes greater pain burden or develops alongside it, and whether it predicts subsequent changes in pain and function. The cohorts differed in age distribution, pain phenotype, recruitment and imaging acquisition, while unequal sample sizes limited the precision of comparisons. The pooled association was sensitive to omission of UPLOAD-2 and to the method used to estimate uncertainty, warranting caution about its generalizability. Exploratory correlations were examined in UPLOAD-2 following the primary findings and according to data availability; despite correction for multiple comparisons, they require confirmation in independent samples. Participant selection depended on the availability of MRI and clinical data, and complete-case analyses may have introduced selection bias. Although baseline assessments were prioritized, later sessions were used for some participants, and the temporal correspondence between imaging and clinical measurements was not uniformly established. Detailed image-quality analyses were concentrated in NEPAL, leaving uncertainty about the contribution of quality differences in the other cohorts. Residual confounding by clinical, behavioral and socioeconomic factors also remains possible. Finally, the present findings establish neither DunedinPACNI’s sensitivity to within-person change nor its added value for individual clinical decisions. Independent longitudinal studies are needed to determine its prognostic relevance in pain populations.

This study extends the investigation of DunedinPACNI to musculoskeletal pain, with the clearest evidence emerging in UPLOAD-2, where higher DunedinPACNI accompanied greater pain burden and poorer physical and cognitive function. The less conclusive findings in the other cohorts and the sensitivity of the pooled estimate indicate that the generalizability of this association remains uncertain. The NEPAL findings further highlight image quality as an important consideration when interpreting relationships between pain and MRI-derived aging measures. Together, these results provide a basis for investigating DunedinPACNI as a marker of aging-related vulnerability in pain populations, with independent longitudinal studies needed to establish its prognostic and clinical relevance.

## Author contributions

YCA conceptualized and designed the study, contributed to data collection, and supervised the analysis and manuscript preparation. YCA, SAC, RBF, and NCE secured funding for their respective projects. AD analyzed the data and drafted the manuscript. PAVH, RBF, SAC, and NCE reviewed and edited the manuscript. The authors declare no conflicts of interest.

## Data and code availability

The data and analysis code supporting the findings of this study are available from the corresponding author upon reasonable request.

## Declaration of generative AI and AI-assisted technologies in manuscript preparation

OpenAI Codex was used to assist with manuscript organization and language editing. After using this tool, the authors reviewed and edited the manuscript and take responsibility for its content.

## Supporting information

Supplementary Material 2 - MRI methods and DunedinPACNI scoring

Supplementary Material 3 - Brain age and epigenetic measures in UPLOAD-2

Supplementary Material 4 - Sensitivity analyses and MRI quality control

Supplementary Material 1 - Cohort characteristics and participant selection

## Data Availability

All data produced in the present study are available upon reasonable request to the authors

