## Supplementary Material 2 - MRI methods and DunedinPACNI scoring for "Pain burden and MRI-estimated pace of aging: A four-cohort study of DunedinPACNI"

### MRI acquisition processing and scoring

This supplement describes the structural MRI acquisitions and processing used in UPLOAD-2, UPBEAT, UCOPE, and NEPAL. All acquisitions used 3-T scanners and a nominal acquired voxel size of 1 × 1 × 1 mm. Anatomical images were processed with the common FreeSurfer [3] workflow described in the main Methods.

### 1. UPLOAD-2

Structural MRI was acquired using Philips Achieva 3-T scanners at UF’s McKnight Brain Institute and UAB. A 32-channel radio-frequency coil was used at UF and an 8-channel head coil at UAB. Both sites acquired high-resolution T1-weighted turbo field echo images using the same reported sequence parameters. Cushions positioned within the head coil were used to minimize head movement [4].

**Table S2.1 UPLOAD-2 acquisition parameters**

| Parameter | Acquisition specification |
| --- | --- |
| Scanner | Philips Achieva, 3 T, at both sites |
| Head coil | UF: 32 channels; UAB: 8 channels |
| Sequence | T1-weighted turbo field echo |
| Repetition time | 7.0 ms |
| Echo time | 3.2 ms |
| Flip angle | 8° |
| Slice orientation and number | Sagittal; 176 slices |
| Acquired voxel size | 1 × 1 × 1 mm |

UF, University of Florida; UAB, University of Alabama at Birmingham.

### 2. UPBEAT

T1-weighted MRI was acquired at UF’s Advanced Magnetic Resonance Imaging and Spectroscopy facility using a Philips MR 7700 3-T scanner (software version 5.9.0.0). Anatomical images were obtained with an inversion-prepared, three-dimensional turbo field echo sequence and Compressed SENSE acceleration. Images were acquired at 1-mm isotropic resolution.

**Table S2.2 UPBEAT acquisition parameters**

| Parameter | Acquisition specification |
| --- | --- |
| Scanner | Philips MR 7700, 3 T |
| Scanner software | 5.9.0.0 |
| Sequence | Inversion-prepared three-dimensional turbo field echo |
| Repetition time | 8.1 ms |
| Echo time | 3.7 ms |
| Inversion-preparation delay | 950 ms |
| Flip angle | 8° |
| Field of view | 256 × 256 × 180 mm |
| Acquired voxel size | 1 × 1 × 1 mm |
| Reconstructed voxel size | Approximately 0.67 × 0.67 × 0.84 mm |
| Acceleration | Compressed SENSE; reduction factor 3 |

### 3. UCOPE

Structural MRI was performed at UF’s McKnight Brain Institute using a Siemens MAGNETOM Prisma 3-T scanner (software version VE11C). High-resolution T1-weighted images were acquired with a three-dimensional magnetization-prepared rapid gradient echo (MPRAGE) sequence. Parallel imaging used GRAPPA with a phase-encoding acceleration factor of 2.

**Table S2.3 UCOPE acquisition parameters**

| Parameter | Acquisition specification |
| --- | --- |
| Scanner | Siemens MAGNETOM Prisma, 3 T |
| Scanner software | VE11C |
| Sequence | T1-weighted three-dimensional MPRAGE |
| Repetition time | 2300 ms |
| Echo time | 2.96 ms |
| Inversion time | 900 ms |
| Flip angle | 9° |
| Field of view | 256 × 256 mm |
| Slice orientation and number | Sagittal; 192 slices |
| Acquired voxel size | 1 × 1 × 1 mm |
| Parallel imaging | GRAPPA; phase-encoding acceleration factor 2 |

The UCOPE inventory comprised 114 T1-weighted sessions, of which 113 had MRIQC outputs and 111 had FreeSurfer reconstructions. Reconstruction identifiers were reconciled with the source images using reconstruction logs and image comparisons, and existing reconstructions were relabeled to their actual acquisition sessions before scores and structural quality measures were regenerated. No FreeSurfer reconstruction was repeated. For this study, session 1 was preferred, with session 3 (phase-2 washout baseline) used when session 1 was unavailable, yielding 49 session-1 scans and one session-3 scan. All 50 selected scans had CNR, surface-hole counts, and estimated total intracranial volume (eTIV).

### 4. NEPAL

NEPAL MRI data were acquired at UF’s McKnight Brain Institute using Philips Achieva and Siemens MAGNETOM Prisma 3-T scanners. Philips acquisitions used a 32-channel radio-frequency coil and a T1-weighted turbo field echo sequence. Siemens acquisitions used a three-dimensional MPRAGE sequence with GRAPPA acceleration. Both protocols provided 1-mm isotropic acquired resolution [1,4].

**Table S2.4 NEPAL acquisition parameters**

| Parameter | Philips acquisition | Siemens acquisition |
| --- | --- | --- |
| Scanner | Philips Achieva, 3 T | Siemens MAGNETOM Prisma, 3 T |
| Scanner software | Not specified | VE11C |
| Head coil | 32 channels | Not specified |
| Sequence | T1-weighted turbo field echo | T1-weighted three-dimensional MPRAGE |
| Repetition time | 7.0 ms | 2300 ms |
| Echo time | 3.2 ms | 2.96 ms |
| Inversion time | Not specified | 900 ms |
| Flip angle | 8° | 9° |
| Field of view | Not specified | 256 × 256 mm |
| Slice orientation | Sagittal | Sagittal |
| Number of slices | 176 | 192 |
| Acquired voxel size | 1 × 1 × 1 mm | 1 × 1 × 1 mm |
| Parallel imaging | Not specified | GRAPPA; acceleration factor 2 |

### 5. Structural processing and score generation

All cohorts used the cross-sectional processing stream of FreeSurfer 7.4.1 [1]. Scores were generated under R 4.3.3 with DunedinPACNI version 0.0.0.1. The same published model and coefficient set were applied in all four cohorts [5].

The package function LoadFreeSurferStats extracted the anatomical feature table from the FreeSurfer reconstructions specified in each scoring subject-session list. The coefs_dk_gwr model comprised an intercept and 315 features, including Desikan–Killiany regional measures and gray–white matter signal intensity ratios. Hyphens in feature names were replaced with periods to match the coefficient names. Scores were exported with ExportDunedinPACNI; coefficients were neither modified nor refitted. All required features were present, and no imputation was performed [5].

Scoring included 106 sessions from 94 participants in UPBEAT, 111 sessions from 50 participants in UCOPE, 331 sessions carrying 208 participant identifiers in UPLOAD-2, and 121 sessions from 108 participants in NEPAL. These are scoring denominators, not independent analytic sample sizes. Participant selection and clinical linkage yielded one MRI per participant for the present study, as described in Supplementary Material 1.

Cohort-standardized exports used the mean and sample standard deviation of one reference MRI per participant. In UPLOAD-2, UPBEAT, and NEPAL, this was the first available scored MRI. In UCOPE, the reference was the first available MRI from actual session 1 or 3, preferring session 1; the 50 reference scans comprised 49 session-1 scans and one session-3 scan. The UCOPE mean was 0.4627995478 and the sample SD was 0.6719969234. These constants were applied to all scored sessions and saved with the regional input tables and raw scores. Statistical models standardized raw scores within each model’s complete-case sample, using the analysis-specific scaling defined in the main Methods.

The 108 selected NEPAL baseline scores were cross-checked against the full 121-session FreeSurfer 7.4.1 export. Raw scores were identical, and the cohort-standardized values agreed to numerical precision. The T1-weighted CNR values also matched the existing clinical-analysis data exactly.

### 6 NEPAL image quality measures

Image-quality measures were linked by exact subject-session identifier to all 108 selected NEPAL MRIs. There were no missing quality measures. Surface-hole counts from mris_euler_number, applied to the left and right orig.nofix surfaces, agreed with the corresponding aseg.stats values for all 121 sessions in the source export. T1-weighted CNR was obtained with MRIQC 0.15.1 [2] . Image-quality associations, thresholds, and sensitivity results are reported in Supplementary Material 4.
