## Supplementary Material 3 - Brain age and epigenetic measures in UPLOAD-2 for "Pain burden and MRI-estimated pace of aging: A four-cohort study of DunedinPACNI"

### Additional aging biomarkers

#### Data source and analytic sample

Additional aging biomarkers were examined in UPLOAD-2 using baseline estimates linked to the participants selected for the present MRI analysis. Among the 207 selected participants, 205 had complete MRI-derived brain-age data and covariates, 174 had complete data for each of the five epigenetic age estimates and DNAmTL, and 179 had complete DunedinPACE data and covariates. The DunedinPACE analysis followed the main MRI-selection rule, including two participants whose earliest available scored MRI was from a later visit; methylation values were from baseline. These numbers represent the analytic samples for the present study. Previously generated biomarker estimates were used; MRI predictions and methylation clocks were not recalculated for these analyses.

#### MRI derived brain age

Brain-age estimates were obtained from baseline T1-weighted MRI using the LocalizedBrainAge U-Net model [10]. T1-weighted images underwent SPM12 voxel-based morphometry preprocessing, including tissue segmentation and transformation to Montreal Neurological Institute space, before application of the model. The participant-level estimates supplied in the cohort dataset were used for the present analyses.

The participant-level brain-age estimate was stored in the source dataset as BrainAgeDBN. Brain-age difference was calculated as predicted age minus chronological age, in years; positive values indicate an older predicted brain age. The supplied BrainAgeDBN_Diff field reproduced this arithmetic definition to numerical precision. Chronological age was also included in the association models. Brain-age difference represents deviation from chronological age.

#### DNA methylation assays and preprocessing

For the five epigenetic age estimates and DNAmTL, DNA methylation was measured using the Illumina Infinium MethylationEPIC BeadChip (EPIC v1). Baseline and follow-up arrays were processed together using the minfi R package and the Illumina HumanMethylationEPIC hg19 annotation [1]. Functional normalization was applied to reduce between-array technical variation captured by the array control probes [3]. Quality control excluded probes with detection $P > 0.01$ in more than 10% of samples, probes containing a single-nucleotide polymorphism at the CpG interrogation or single-base extension site, and probes on the sex chromosomes. Processed methylation beta values were used to derive the epigenetic estimates. The present study used baseline biomarker values.

### Epigenetic age and telomere length measures

Five DNA methylation age estimates were evaluated: the Horvath multi-tissue clock [5], Hannum clock [4], Skin and Blood clock [6], PhenoAge [7], and GrimAge [8]. The first three were developed to estimate chronological age; PhenoAge and GrimAge incorporate phenotypic-age and mortality-related information, respectively. For each age estimate, the analysed difference was the estimate minus chronological age. These differences were evaluated with chronological age included as a covariate and were not interpreted as blood-cell-composition-adjusted intrinsic age acceleration.

DNA methylation-estimated telomere length (DNAmTL) was evaluated separately [9]. DNAmTL estimates telomere length in kilobases from methylation measurements; it is neither an age estimate nor a direct laboratory measurement of telomere length. Analyses used the direct DNAmTL value with adjustment for chronological age, sex, and recruitment site.

### DunedinPACE

DunedinPACE estimates the pace of multisystem physiological aging from blood DNA methylation using a model trained on longitudinal changes in 19 physiological biomarkers in the Dunedin Study [2]. For UPLOAD-2, baseline whole-genome methylation beta values preprocessed with Noob were supplied to PACEProjector() from the DunedinPACE R package, version 0.99.0, under R 4.3. Higher scores indicate a faster estimated pace of aging. DunedinPACE was analysed in its original score scale, without subtracting chronological age; age was included as a covariate in the association analysis.

### Association analyses and derivation checks

Separate complete-case models examined associations of DunedinPACNI with each biomarker, adjusting for chronological age, sex, and recruitment site. Associations were summarized as partial Pearson correlations. The eight biomarker comparisons and eight clinical or functional comparisons constituted the 16-test exploratory family described in the main Statistical Analysis section. Benjamini–Hochberg correction was applied jointly across this family. Missing biomarker or covariate values were not imputed for these association analyses.

Age-difference variables were verified against the corresponding predictions minus chronological age. Sensitivity analyses compared available age-residual fields and alternative DNAmTL parameterizations. The historical DNAmTL_Diff field subtracted age in years from length in kilobases; the direct DNAmTL estimate was retained because this subtraction does not define age acceleration. Results of these checks are reported in Supplementary Material 4.
