## Supplementary Material 4 - Sensitivity analyses and MRI quality control for "Pain burden and MRI-estimated pace of aging: A four-cohort study of DunedinPACNI"

### Sensitivity analyses and quality control

This supplement reports additional analyses of participant selection, age adjustment, pain-group definitions, image quality, and processing version. Unless specified otherwise, regression models retained the covariates of the corresponding primary analysis. Continuous exposures and DunedinPACNI were standardized within each complete-case sample; age was retained in years. Binary contrasts are expressed as differences in DunedinPACNI SDs.

### MRI selection and clinical data availability

#### Table S4.1. Primary and first-session MRI sample sizes

| Cohort | Primary n | Session 1 n | Primary $\beta$ | Session 1 $\beta$ |
| --- | --- | --- | --- | --- |
| UPLOAD-2 | 206 | 204 | 0.228 | 0.250 |
| NEPAL | 95 | 95 | 0.065 | 0.065 |
| UPBEAT | 92 | 91 | 0.051 | 0.050 |
| UCOPE | 48 | 47 | 0.284 | 0.323 |

UCOPE used session 1 where available and session 3 (phase-2 washout baseline) for one participant, with corresponding clinical data. Restriction to session 1 removed that participant, two fallback MRIs in UPLOAD-2, and one in UPBEAT, reducing n from 441 to 437. Clinical pain remained baseline in the other cohorts.

#### Table S4.2. Conventional pooled sensitivity estimates

| Analysis | $\beta$ | 95% CI | P | $I^2$, % |
| --- | --- | --- | --- | --- |
| Primary | 0.146 | 0.038, 0.253 | 0.008 | 38.9 |
| Session 1 MRI only | 0.159 | 0.034, 0.283 | 0.012 | 53.3 |
| Quadratic age | 0.155 | 0.039, 0.272 | 0.009 | 47.1 |

Four-cohort DerSimonian–Laird random-effects meta-analyses used normal-approximation inference. Primary Hartung–Knapp inference gave $\beta = 0.146$ (95% CI −0.025 to 0.316), $P = 0.0725$, using the same between-cohort variance ($\tau^2 = 0.004593$). Primary Cochran $Q = 4.907$ (3 degrees of freedom).

#### Table S4.3. First available follow-up pain when baseline pain was missing

| Cohort | n | $\beta$ | 95% CI | P |
| --- | --- | --- | --- | --- |
| UPLOAD-2 | 207 | 0.228 | 0.104, 0.352 | $<0.001$ |
| UPBEAT | 93 | 0.044 | −0.158, 0.245 | 0.669 |

One later pain assessment was used in each cohort. Follow-up values were confined to this sensitivity analysis and were not substituted into the primary baseline-pain models.

### Age adjustment and sex or gender interactions

#### Table S4.4. Linear and quadratic age adjustment

| Cohort and age model | n | β | 95% CI | P |
| --- | --- | --- | --- | --- |
| UPLOAD-2 linear | 206 | 0.228 | 0.104, 0.353 | <0.001 |
| UPLOAD-2 quadratic | 206 | 0.229 | 0.104, 0.354 | <0.001 |
| NEPAL linear | 95 | 0.065 | −0.070, 0.200 | 0.339 |
| NEPAL quadratic | 95 | 0.068 | −0.070, 0.205 | 0.330 |
| UPBEAT linear | 92 | 0.051 | −0.150, 0.252 | 0.613 |
| UPBEAT quadratic | 92 | 0.051 | −0.151, 0.253 | 0.615 |
| UCOPE linear | 48 | 0.284 | −0.006, 0.574 | 0.055 |
| UCOPE quadratic | 48 | 0.333 | 0.054, 0.612 | 0.020 |

Linear and quadratic specifications used identical complete cases within each cohort. Quadratic models included both age and age squared. Models adjusted for age and the cohort-specific sex or gender variable, with site in UPLOAD-2 and scanner in NEPAL. Continuous pain and PACNI were standardized within each complete-case sample.

#### Table S4.5. Modification of the WOMAC association by sex or gender

| Cohort | n | Interaction β | 95% CI | P |
| --- | --- | --- | --- | --- |
| UPLOAD-2 | 206 | 0.186 | −0.067, 0.440 | 0.148 |
| NEPAL | 95 | −0.035 | −0.319, 0.249 | 0.808 |
| UPBEAT | 92 | 0.088 | −0.329, 0.506 | 0.675 |
| UCOPE | 48 | −0.146 | −1.137, 0.845 | 0.768 |

The interaction coefficient is the difference in the standardized WOMAC slope for female versus male participants.

### Pain group comparisons

#### Table S4.6. Pain-group contrasts and alternative definitions

| Comparison | n | Difference, SD | 95% CI | P |
|---|---|---|---|---|
| UPLOAD-2 III–IV vs 0–II | 203 | 0.372 | 0.094, 0.651 | 0.009 |
| UPBEAT III–IV vs 0–II | 93 | −0.132 | −0.596, 0.332 | 0.573 |
| UPLOAD-2 III–IV vs I–II | 171 | 0.380 | 0.081, 0.679 | 0.013 |
| NEPAL pain presence all ages | 96 | −0.020 | −0.324, 0.284 | 0.897 |
| NEPAL pain presence age ≥45 | 75 | −0.170 | −0.644, 0.303 | 0.475 |
| UPBEAT III–IV vs I–II | 75 | −0.182 | −0.663, 0.298 | 0.452 |

GCPS grades III–IV were compared with grades 0–II in the main group analysis and grades I–II in the sensitivity analysis. NEPAL contrasts compare pain present with pain absent. Each model retained cohort-specific primary covariates. These comparisons used complete cases for the relevant exposure and therefore have different sample sizes from the WOMAC models. Models adjusted for age and sex or gender, plus recruitment site in UPLOAD-2 and scanner in NEPAL. DunedinPACNI was standardized within each complete-case sample. GCPS, Graded Chronic Pain Scale; SD, standard deviation.

### NEPAL image quality

Quality-control records were available for all 108 selected NEPAL participants. The source file contained 121 sessions from these participants; one selected MRI per participant entered the analyses. All 108 scans had CNR and surface-hole data; the covariate-adjusted DunedinPACNI analyses included 107 participants because one lacked age information. Total surface holes ranged from 6 to 112 (median 21.5). The 95th-percentile threshold was 52.25 holes, calculated across all selected scans before clinical complete-case restriction. Six scans exceeded this threshold; none exceeded 200 holes.

Associations of quality measures with DunedinPACNI were estimated using linear regression and partial Pearson correlations adjusted for age, sex, and scanner (Table S4.7; Figure 4). Partial-correlation tests accounted for all adjustment variables. Lower CNR and more surface holes were associated with higher DunedinPACNI.

#### Table S4.7. Associations of image quality with DunedinPACNI

| Measure | n | Partial r | $\beta$ [95% CI] | P |
| --- | --- | --- | --- | --- |
| T1 contrast-to-noise ratio | 107 | −0.361 | −0.305 [−0.459, −0.150] | $<0.001$ |
| Total surface holes | 107 | 0.256 | 0.160 [0.041, 0.279] | 0.009 |

Models adjusted for age, sex, and scanner. $\beta$ represents SD higher DunedinPACNI per SD higher quality measure. Partial r is the Pearson correlation after removing these covariates from both variables; P values use the full model residual degrees of freedom ($n - 5$). All tests were two-sided and nominal. CNR, contrast-to-noise ratio; CI, confidence interval; SD, standard deviation.

### Table S4.8. WOMAC associations after quality adjustment or exclusions

| Model | n | $\beta$ | 95% CI | P |
| --- | --- | --- | --- | --- |
| Primary | 95 | 0.065 | −0.070, 0.200 | 0.339 |
| Add total surface holes | 95 | 0.048 | −0.084, 0.180 | 0.472 |
| Add T1 contrast-to-noise ratio | 95 | 0.009 | −0.124, 0.142 | 0.892 |
| Add both quality measures | 95 | 0.002 | −0.129, 0.132 | 0.980 |
| Exclude highest 5% of holes | 89 | 0.052 | −0.086, 0.191 | 0.454 |
| Exclude >200 holes | 95 | 0.065 | −0.070, 0.200 | 0.339 |

All four quality-adjustment models used the same 95 complete cases. The WOMAC estimate decreased after adding CNR and approached zero after joint adjustment for CNR and surface holes; the primary association was already nonsignificant. The six scans above the selected-sample 95th percentile were also in the primary complete-case sample, reducing n from 95 to 89 in the exclusion analysis. The >200-hole rule excluded no participants. These exclusions apply only to sensitivity analyses; all selected scans were retained in the primary analysis. Differences between model coefficients were descriptive and were not formally tested. CNR, contrast-to-noise ratio; CI, confidence interval; SD, standard deviation. P values were two-sided and nominal.

#### Pain and image quality

To examine whether the quality measures were themselves associated with pain, additional exploratory models treated each quality measure as the outcome and WOMAC severity or pain status as the exposure. Models adjusted for age, sex, and scanner. Continuous exposure and outcome variables were standardized within each complete-case sample; binary pain-status estimates compare pain present with pain absent in quality-measure SDs. Unadjusted pain-group comparisons used Welch t tests. These analyses used two-sided nominal P values and were not part of the 16-comparison UPLOAD-2 FDR family. Full adjusted estimates are presented in Table S4.13.

Participants with pain had lower CNR than participants without pain in the unadjusted comparison (mean ± SD, $3.31 \pm 0.41$, $n = 54$, vs $3.51 \pm 0.45$, $n = 42$; $P = 0.030$). Surface-hole counts did not differ significantly ($26.80 \pm 17.84$ vs $23.98 \pm 12.61$; $n = 54$ and 42, respectively; $P = 0.367$).

After covariate adjustment, pain presence was not significantly associated with CNR (difference = −0.311 SD, 95% CI −0.672 to 0.051, $P = 0.091$) or surface holes (−0.125 SD, $P = 0.614$). Higher WOMAC severity was associated with lower CNR ($\beta = -0.197$, 95% CI −0.352 to −0.043; partial $r = -0.258$, $P = 0.013$), but not significantly with surface holes. These results distinguish the association of image quality with DunedinPACNI from the associations between pain and quality; they do not establish a causal pathway.

### FreeSurfer processing version

In UPLOAD-2, scores from FreeSurfer 7.1.0 and 7.4.1 were available for the same 207 selected participants. Paired-score comparisons used one observation per participant. The WOMAC models used identical complete cases ($n = 206$) with age, sex, and recruitment-site adjustment.

#### Table S4.9. WOMAC associations by FreeSurfer version

| Version | n | $\beta$ | 95% CI | P |
| --- | --- | --- | --- | --- |
| FreeSurfer 7.1.0 | 206 | 0.238 | 0.113, 0.363 | <0.001 |
| FreeSurfer 7.4.1 | 206 | 0.228 | 0.104, 0.353 | <0.001 |

UPLOAD-2 analyses used the same 206 participants for both FreeSurfer versions. Models adjusted for age, sex, and recruitment site. WOMAC pain and DunedinPACNI were standardized within each complete-case sample. CI, confidence interval. All tests were two-sided.

#### Table S4.10. Agreement of paired PACNI scores

| Statistic | Estimate |
| --- | --- |
| Pearson r | 0.981 |
| Absolute-agreement ICC | 0.981 |
| Mean difference, 7.4.1 minus 7.1.0 | 0.001218 |
| Paired difference P | 0.887 |
| Lower and upper limits of agreement | −0.241, 0.243 |
| Proportional-bias slope | 0.005451 |
| Proportional-bias P | 0.692 |

Agreement analyses used supplied raw PACNI scores. ICC denotes the two-way absolute-agreement single-measure intraclass correlation coefficient. Bland–Altman limits equal the mean difference ±1.96 SDs of paired differences. Proportional bias was assessed by regressing paired differences on paired means. The paired difference and proportional-bias tests were two-sided. Paired analyses included 207 UPLOAD-2 participants, each contributing one MRI.

### Biomarker parameterization checks

In the same 174 UPLOAD-2 participants, available age-residual fields yielded the same age-, sex-, and site-adjusted partial correlations and P values as the corresponding age-difference fields, to numerical precision. Direct DNAm-estimated telomere length, the supplied residual, and the historical age-subtracted field likewise yielded partial $r = -0.039$ and $P = 0.609$. The direct length estimate was retained because subtracting age in years from length in kilobases does not define age acceleration. These parameterization checks do not constitute additional independent biomarker findings; the principal correlations are presented in Table 3.

#### Covariate adjustment

WOMAC coefficients were compared across nested models using the same participants and standardization constants within each cohort. These comparisons describe changes in estimates with adjustment; they are not tests of differences between coefficients.

**Table S4.11. WOMAC associations across adjustment models**

| Cohort | Adjustment | n | $\beta$ | 95% CI | P |
|---|---|---|---|---|---|
| UPLOAD-2 | Unadjusted | 206 | 0.173 | 0.037, 0.309 | 0.013 |
| UPLOAD-2 | Age and sex/gender | 206 | 0.243 | 0.115, 0.370 | <0.001 |
| UPLOAD-2 | Full primary | 206 | 0.228 | 0.104, 0.353 | <0.001 |
| NEPAL | Unadjusted | 95 | 0.312 | 0.117, 0.508 | 0.002 |
| NEPAL | Age and sex/gender | 95 | 0.081 | −0.065, 0.227 | 0.275 |
| NEPAL | Full primary | 95 | 0.065 | −0.070, 0.200 | 0.339 |
| UPBEAT | Unadjusted | 92 | 0.082 | −0.127, 0.291 | 0.437 |
| UPBEAT | Full primary | 92 | 0.051 | −0.150, 0.252 | 0.613 |
| UCOPE | Unadjusted | 48 | 0.357 | 0.079, 0.634 | 0.013 |
| UCOPE | Full primary | 48 | 0.284 | −0.006, 0.574 | 0.055 |

$\beta$ is the difference in DunedinPACNI SDs per SD higher WOMAC pain. Full models adjusted for age and sex or gender, plus site in UPLOAD-2 and scanner in NEPAL. For UPBEAT and UCOPE, the age- and sex- or gender-adjusted model was the full model. CI, confidence interval; SD, standard deviation. P values are two-sided and nominal.

**Table S4.12. Covariate estimates in the full primary models**

| Cohort | n | Covariate | B | 95% CI | P |
| --- | --- | --- | --- | --- | --- |
| UPLOAD-2 | 206 | Age, per year | 0.050 | 0.035, 0.066 | <0.001 |
| UPLOAD-2 | 206 | Female vs male | −0.089 | −0.345, 0.168 | 0.496 |
| UPLOAD-2 | 206 | UAB vs UF | 0.457 | 0.204, 0.709 | <0.001 |
| NEPAL | 95 | Age, per year | 0.033 | 0.026, 0.039 | <0.001 |
| NEPAL | 95 | Female vs male | 0.055 | −0.208, 0.318 | 0.678 |
| NEPAL | 95 | Philips vs Siemens | −0.781 | −1.155, −0.408 | <0.001 |
| UPBEAT | 92 | Age, per year | 0.061 | 0.025, 0.096 | <0.001 |
| UPBEAT | 92 | Female vs male | −0.032 | −0.453, 0.389 | 0.880 |
| UCOPE | 48 | Age, per year | 0.032 | −0.009, 0.073 | 0.127 |
| UCOPE | 48 | Female vs male | 0.209 | −0.423, 0.842 | 0.508 |

B is expressed in DunedinPACNI SDs per year of age or as the adjusted difference between the indicated categories. Age was mean-centered but not standardized. All estimates come from the full primary model, which also included standardized WOMAC pain. Male, UF, and Siemens were the demographic, site, and scanner reference categories, respectively. UPBEAT used recorded gender identity; the other cohorts used the study-recorded demographic field described in the main Methods. UF, University of Florida; UAB, University of Alabama at Birmingham. P values are two-sided and nominal.

**Table S4.13. Pain severity and pain status in relation to image quality**

| Pain measure | Quality outcome | n | Estimate | 95% CI | P |
| --- | --- | --- | --- | --- | --- |
| WOMAC severity | T1 CNR | 95 | −0.197 | −0.352, −0.043 | 0.013 |
| WOMAC severity | Total surface holes | 95 | 0.107 | −0.109, 0.322 | 0.328 |
| Pain present vs absent | T1 CNR | 96 | −0.311 | −0.672, 0.051 | 0.091 |
| Pain present vs absent | Total surface holes | 96 | −0.125 | −0.616, 0.366 | 0.614 |

Models adjusted for age, sex, and scanner. For WOMAC severity, the estimate is the difference in the quality outcome, in SD units, per SD higher WOMAC pain. For pain status, it is the adjusted difference in quality-outcome SDs between participants with pain and those without pain. Thus, the two exposure types use different coefficient scales. CNR, contrast-to-noise ratio; CI, confidence interval; SD, standard deviation. P values are two-sided and nominal, without multiplicity correction. The CNR and surface-hole analyses included 95 participants with WOMAC data or 96 with pain-status data.
