## Supplementary Material 1 - Cohort characteristics and participant selection for "Pain burden and MRI-estimated pace of aging: A four-cohort study of DunedinPACNI"

### Supplementary Material 1. Cohort descriptions, participant flow, and characteristics of the MRI samples used in the DunedinPACNI study.

#### 1. UPLOAD-2

##### Study overview

Understanding Pain and Limitations in Osteoarthritic Disease 2 (UPLOAD-2) is a prospective observational study conducted at the University of Florida (UF) and the University of Alabama at Birmingham (UAB). Recruitment between August 2015 and May 2017 targeted community-dwelling adults aged 45–85 years who self-identified as non-Hispanic Black or White. The parent cohort included adults with and without knee pain. Participants with knee pain were screened for clinical knee osteoarthritis using a questionnaire based on validated criteria [3,4].

Exclusion criteria included other rheumatologic conditions that could explain knee pain, index-knee surgery, uncontrolled hypertension, peripheral neuropathy or neurologic disorders, cardiovascular or peripheral arterial disease, serious psychiatric illness requiring hospitalization within the preceding year, pregnancy, and chronic opioid use. Assessments included demographic and anthropometric measures, the Graded Chronic Pain Scale (GCPS), the Western Ontario and McMaster Universities Osteoarthritis Index (WOMAC), physical performance, cognition, and MRI. All procedures were approved by the institutional review boards at both sites, with UF serving as the IRB of record (UF IRB01). Participants provided informed consent.

##### Participant selection

The available clinical dataset contained 253 unique baseline participants. After removal of a documented duplicate MRI identifier, 207 participants had a linked DunedinPACNI score. One MRI per participant was retained: 205 baseline scans and the earliest available later scan for two participants without a baseline score. The remaining 46 clinical participants had no matching supplied MRI score. Baseline WOMAC pain was missing for one selected participant; 206 had complete scores, pain, age, demographic, and site data for the primary model.

#### Figure S1 Selection of the UPLOAD-2 sample

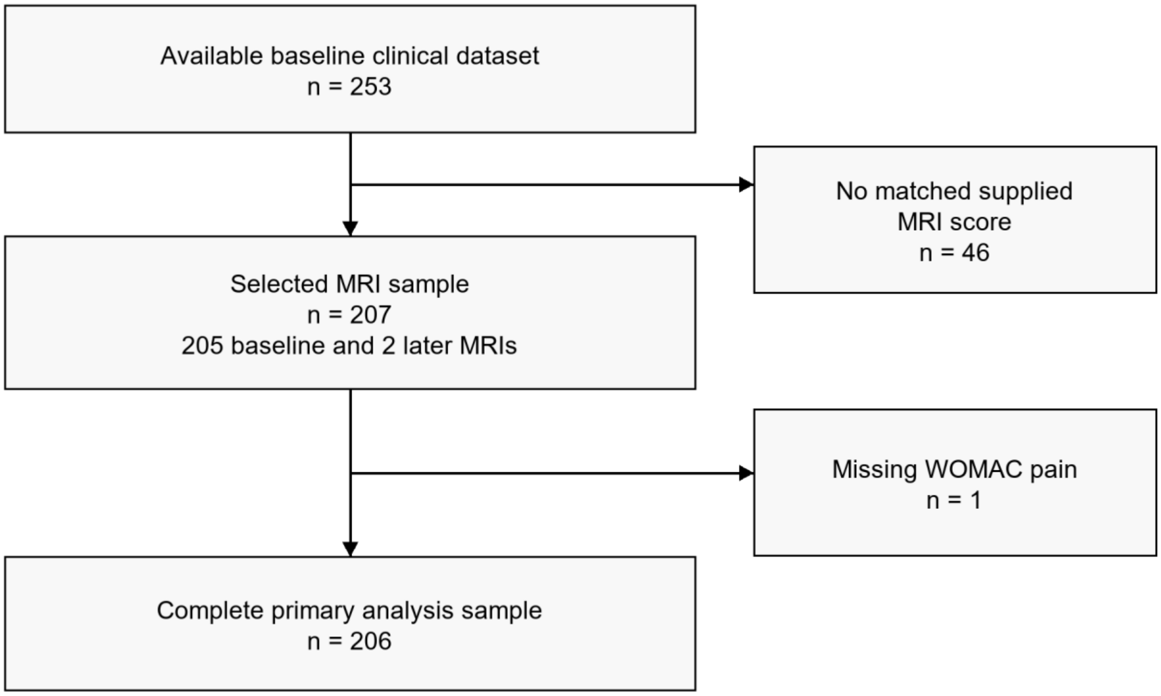


#### Table S1 Characteristics of the UPLOAD-2 MRI sample

The selected sample comprised 207 participants, with a mean age of 58.1 years (SD 8.3; range 45–80). WOMAC pain was available for 206 participants. Descriptive statistics below include all selected MRI participants, using the available observations for each measure; 206 contributed to the primary analysis.

| Characteristic | n | Value |
| --- | --- | --- |
| Age, years | 207 | 58.1 (8.3) |
| Gender — Male | — | 72 (34.8) |
| Gender — Female | — | 135 (65.2) |
| Race and ethnicity — Non-Hispanic Black | — | 94 (45.4) |
| Race and ethnicity — Non-Hispanic White | — | 113 (54.6) |
| Study site — UF | — | 127 (61.4) |
| Study site — UAB | — | 80 (38.6) |
| WOMAC pain, 0–20 | 206 | 5.4 (4.9) |
| DunedinPACNI, supplied score | 207 | -0.040 (0.632) |

| Characteristic | n | Value |
| --- | --- | --- |
| Body mass index, $kg/m^2$ | 207 | 30.6 (6.3) |
| GCPS pain intensity | 205 | 41.7 (29.6) |
| GCPS interference | 205 | 32.5 (32.4) |
| SPPB total, 0–12 | 207 | 9.9 (1.6) |
| MoCA total, 0–30 | 207 | 24.6 (3.5) |
| GCPS grade — 0 | — | 32 (15.5) |
| GCPS grade — I | — | 75 (36.2) |
| GCPS grade — II | — | 36 (17.4) |
| GCPS grade — III | — | 40 (19.3) |
| GCPS grade — IV | — | 20 (9.7) |
| GCPS grade — Missing | — | 4 (1.9) |

Values are mean (SD) for continuous measures and number (%) for categories. The n column gives available observations for continuous measures. All percentages use the full selected MRI sample as denominator; missing or unknown categories are retained. No additional imputation was performed for these summaries. SD, standard deviation; WOMAC, Western Ontario and McMaster Universities Osteoarthritis Index.

GCPS, Graded Chronic Pain Scale. SPPB, Short Physical Performance Battery; MoCA, Montreal Cognitive Assessment; UF, University of Florida; UAB, University of Alabama at Birmingham.

#### 2. UPBEAT

##### Study overview

Understanding Pain Biology in Elders Across Time (UPBEAT) is a prospective longitudinal study at UF examining biopsychosocial and neurobiological factors associated with pain and mobility decline. Eligible participants were community-dwelling adults aged 60 years or older from all racial and ethnic backgrounds. Recruitment encompassed a range of pain experiences and was not restricted to knee osteoarthritis.

Exclusions included diagnosed neurologic disease, inability to provide informed consent or complete study measures, recent medical events that could interfere with assessment, illicit drug use or a history of substance-use dependence, and medications or conditions posing a participation risk. Baseline assessments covered demographic and anthropometric characteristics, pain history, GCPS and WOMAC questionnaires, cognition, and neuroimaging. The baseline clinical dataset combined the initial health and physical assessment records. All participants provided informed consent under UF approval IRB202200153.

##### Participant selection

The available dataset contained 167 unique participants with baseline clinical records. MRI scores were available for 94: 93 contributed baseline MRI and one contributed the earliest available later MRI. The other 73 clinical participants had no matching supplied MRI score. Baseline pain and demographic measures were linked to the selected scans. One participant lacked WOMAC pain and another had an unknown gender category, leaving 92 with complete data for the primary model.

#### Figure S2 Selection of the UPBEAT sample

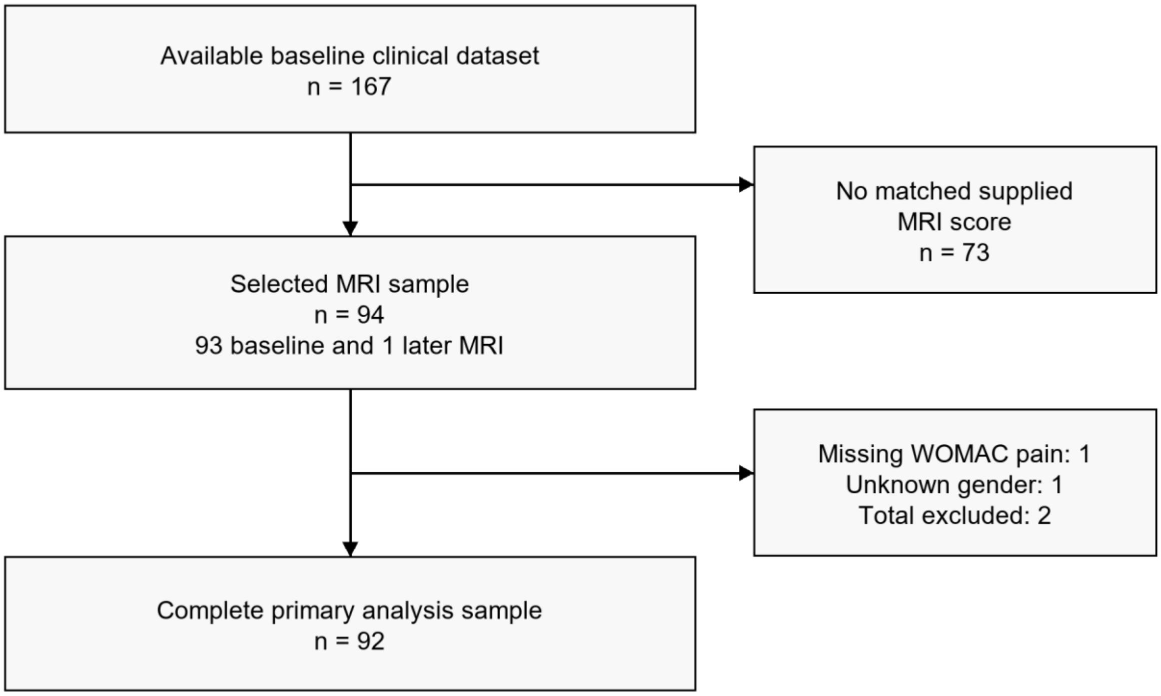


#### Table S2 Characteristics of the UPBEAT MRI sample

The selected sample comprised 94 participants, with a mean age of 69.3 years (SD 5.9; range 60–86). WOMAC pain was available for 93 participants. Descriptive statistics below include all selected MRI participants, using the available observations for each measure; 92 contributed to the primary analysis.

| Characteristic | n | Value |
| --- | --- | --- |
| Age, years | 94 | 69.3 (5.9) |
| Gender identity — Female | — | 62 (66.0) |
| Gender identity — Male | — | 31 (33.0) |
| Gender identity — Unknown | — | 1 (1.1) |
| Race and ethnicity — Non-Hispanic White | — | 78 (83.0) |
| Race and ethnicity — Non-Hispanic Black | — | 8 (8.5) |
| Race and ethnicity — Hispanic | — | 7 (7.4) |
| Race and ethnicity — Other | — | 1 (1.1) |
| WOMAC pain, 0–20 | 93 | 4.8 (3.9) |
| DunedinPACNI, supplied score | 94 | -0.223 (0.621) |

| **Characteristic** | **n** | **Value** |
| --- | --- | --- |
| Body mass index, $kg/m^2$ | 92 | 28.8 (6.4) |
| GCPS pain intensity | 94 | 39.0 (26.2) |
| GCPS disability | 94 | 23.0 (27.0) |
| GCPS grade — 0 | — | 18 (19.1) |
| GCPS grade — I | — | 31 (33.0) |
| GCPS grade — II | — | 22 (23.4) |
| GCPS grade — III | — | 14 (14.9) |
| GCPS grade — IV | — | 9 (9.6) |

Values are mean (SD) for continuous measures and number (%) for categories. The n column gives available observations for continuous measures. All percentages use the full selected MRI sample as denominator; missing or unknown categories are retained. No additional imputation was performed for these summaries. SD, standard deviation; WOMAC, Western Ontario and McMaster Universities Osteoarthritis Index.

GCPS, Graded Chronic Pain Scale. The demographic field records gender identity.

### 3. UCOPE

#### Study overview

Understanding Cognition, Oxytocin, and Pain in Elders (UCOPE) is a randomized, double-blind crossover trial at UF investigating intranasal oxytocin and pain. The MRI sample used here comprised adults with chronic musculoskeletal pain, predominantly knee osteoarthritis. The parent trial’s knee-osteoarthritis group included community-dwelling adults aged 45 years or older meeting American College of Rheumatology clinical criteria; the broader trial also permitted chronic back pain [2].

Key exclusions concerned cognitive impairment, serious psychiatric illness, systemic inflammatory arthropathies, clinically relevant cardiovascular disease, substantial nasal pathology, pregnancy, oxytocin hypersensitivity, and concurrent interventional research. Assessments included demographic information, pain and physical-function questionnaires, physical performance, cognition, and MRI. Participants provided written informed consent under UF approval IRB201801467. The present study used phase-specific baseline MRI and clinical observations to examine pain–DunedinPACNI associations; treatment effects were outside its scope.

#### Participant selection

The cleaned clinical dataset contained 106 unique participants, 48 of whom had a linked MRI score; the remaining 58 had no matching supplied score. Phase-1 records supplied demographic information for two additional participants with MRI scores, yielding a selected sample of 50. After reconstructions were assigned to their actual acquisition sessions, one MRI per participant was retained: session 1 where available ($n = 49$), or session 3, the phase-2 washout baseline ($n = 1$). Clinical measures were taken from the corresponding phase-specific baseline records. WOMAC pain remained unavailable for the two participants linked through phase-1 records, leaving 48 with complete data for the primary model.

#### Figure S3 Selection of the UCOPE sample

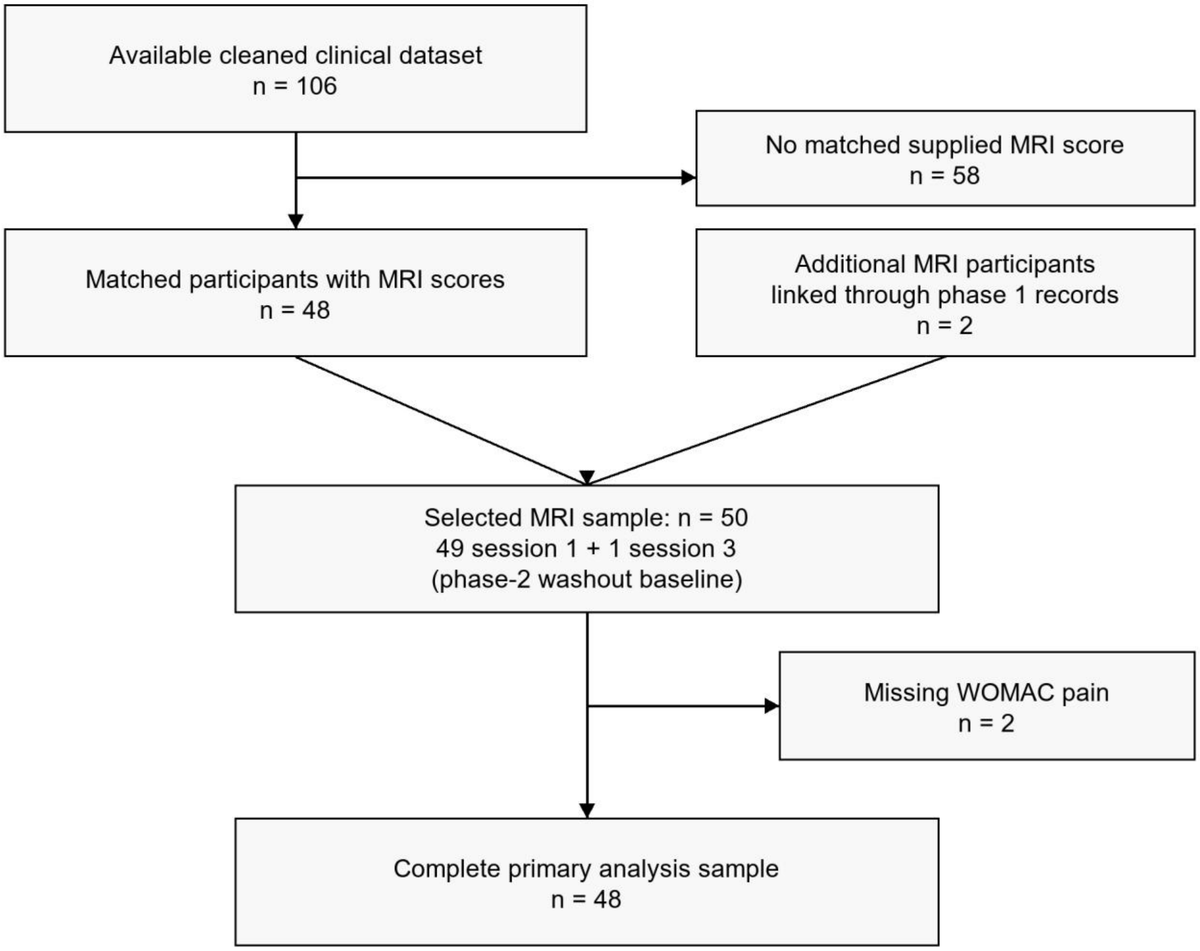


#### Table S3 Characteristics of the UCOPE MRI sample

The selected sample comprised 50 participants, with a mean age of 66.7 years (SD 7.6; range 46–88). WOMAC pain was available for 48 participants. Descriptive statistics below include all selected MRI participants, using the available observations for each measure; 48 contributed to the primary analysis.

| Characteristic | n | Value |
| --- | --- | --- |
| Age, years | 50 | 66.7 (7.6) |
| Sex — Male | — | 13 (26.0) |
| Sex — Female | — | 37 (74.0) |
| Ethnicity — Hispanic or Latino | — | 2 (4.0) |
| Ethnicity — Not Hispanic or Latino | — | 45 (90.0) |

| Characteristic | n | Value |
| --- | --- | --- |
| Ethnicity — Unknown | — | 1 (2.0) |
| Ethnicity — Missing | — | 2 (4.0) |
| WOMAC pain, 0–20 | 48 | 5.9 (3.5) |
| DunedinPACNI, supplied score | 50 | 0.463 (0.672) |
| WOMAC physical function, 0–68 | 48 | 20.6 (11.6) |
| WOMAC total, 0–96 | 48 | 29.3 (15.6) |

Values are mean (SD) for continuous measures and number (%) for categories. The n column gives available observations for continuous measures. All percentages use the full selected MRI sample as denominator; missing or unknown categories are retained. No additional imputation was performed for these summaries. SD, standard deviation; WOMAC, Western Ontario and McMaster Universities Osteoarthritis Index.

### 4 NEPAL

#### Study overview

Neuromodulatory Examination of Pain and Mobility Across the Lifespan (NEPAL) is a UF study examining age-related differences in pain modulation and function among community-dwelling adults with and without chronic pain. Published reports describe both younger and older participants, standardized pain-history interviews and body-region assessments, and MRI on Philips and Siemens scanners. The current analysis used the expanded dataset available for this project [1,4].

Participants were recruited through flyers, newspaper advertisements, and word of mouth and underwent telephone screening followed by an in-person assessment. Exclusion criteria included conditions affecting the brain, serious psychiatric illness, uncontrolled hypertension or major cardiovascular disease, systemic rheumatic disorders, chronic opioid use, MRI contraindications, and cognitive impairment. All participants provided informed consent. Study procedures were approved by the University of Florida Institutional Review Board (IRB201401056).

#### Participant selection

The available clinical dataset contained 121 visit records representing 108 unique participants: 108 first-visit records and 13 second-visit records. All 108 participants had a linked baseline DunedinPACNI score, and one MRI was retained per person. Baseline WOMAC pain was missing for 13 participants, one of whom also lacked age; 95 had complete scores, pain, age, sex, and scanner information for the primary model.

#### Figure S4 Selection of the NEPAL sample

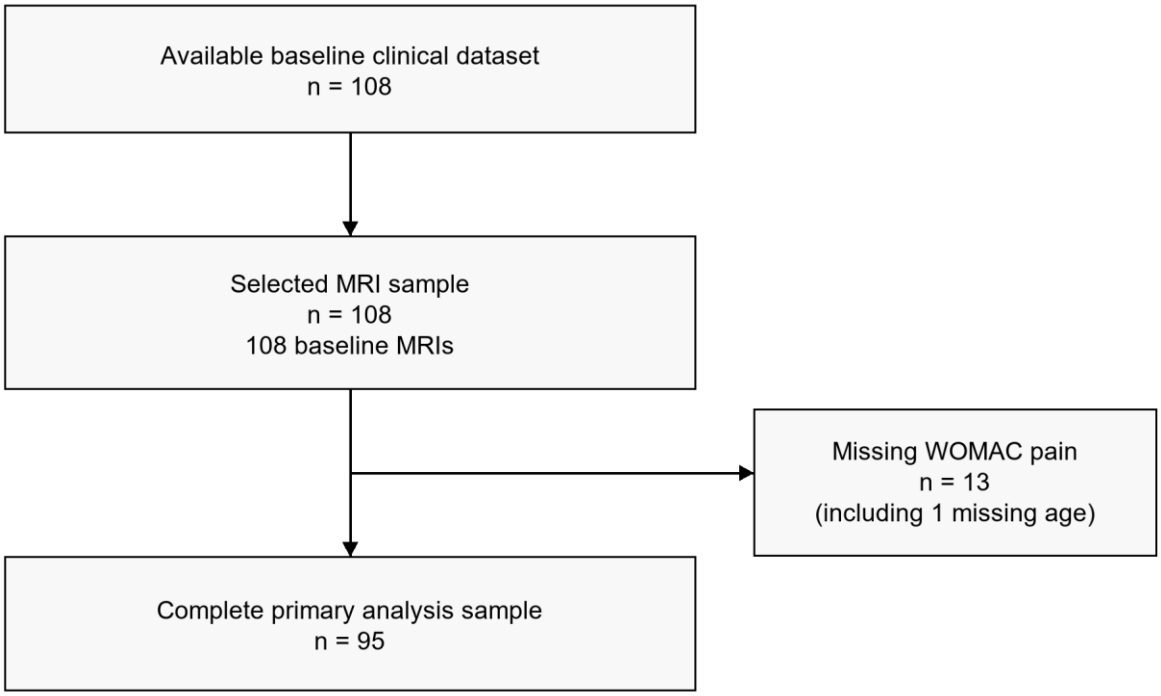


#### Table S4 Characteristics of the NEPAL MRI sample

The selected sample comprised 108 participants, with a mean age of 57.5 years (SD 23.1; range 19.2–94). WOMAC pain was available for 95 participants. Descriptive statistics below include all selected MRI participants, using the available observations for each measure; 95 contributed to the primary analysis.

| Characteristic | n | Value |
| --- | --- | --- |
| Age, years | 107 | 57.5 (23.1) |
| Sex — Female | — | 63 (58.3) |
| Sex — Male | — | 45 (41.7) |
| Race and ethnicity — Caucasian | — | 87 (80.6) |
| Race and ethnicity — Hispanic | — | 8 (7.4) |
| Race and ethnicity — African American | — | 6 (5.6) |
| Race and ethnicity — Pacific Islander | — | 3 (2.8) |
| Race and ethnicity — Asian | — | 3 (2.8) |
| Race and ethnicity — Missing | — | 1 (0.9) |

| **Characteristic** | **n** | **Value** |
| --- | --- | --- |
| Scanner — Philips | — | 89 (82.4) |
| Scanner — Siemens | — | 19 (17.6) |
| WOMAC pain, 0–20 | 95 | 2.9 (3.7) |
| DunedinPACNI, supplied score | 108 | 0.022 (0.892) |

Values are mean (SD) for continuous measures and number (%) for categories. The n column gives available observations for continuous measures. All percentages use the full selected MRI sample as denominator; missing or unknown categories are retained. No additional imputation was performed for these summaries. SD, standard deviation; WOMAC, Western Ontario and McMaster Universities Osteoarthritis Index.
